# The prevalence and determinants of silicosis among current and ex-gemstone miners in Mererani, northern Tanzania: a cross-sectional study

**DOI:** 10.64898/2026.12.08.26369506

**Authors:** Patrick Howlett, Bibie Said, Emmanuel Mwanga, Idd Godfrey, Alexander Mbuya, David Rees, Paul Cullinan, Onn Min Kon, Stellah George Mpagama, Johanna Feary

## Abstract

**Objectives:** Detailed studies of silicosis among small-scale miners are lacking. We estimated silicosis prevalence and exposure-response relationships among current Tanzanite gemstone miners, ex-miners and persons who pan mine tailings in Mererani, northern Tanzania.

**Methods:** We performed a cross-sectional study in Mererani between March and June 2024. Silicosis was defined as ILO ≥1/0 small opacities or any large opacities on a chest X-ray. Inverse probability weights were used to adjust prevalence for selection bias. Logistic regression modelled the association of silicosis with years of work and estimated cumulative respirable crystalline silica (RCS) exposure, stratified by miner and ex-miner status.

**Results:** Of 1341 eligible participants, 1121 (84%) were miners, 93 (7%) were ex-miners and 127 (9%) were community members (including 77 persons who pan mine tailings). Among current miners, weighted and unweighted silicosis prevalence was 13.4% (95% CI 11.1, 16.0) and 11.6% (95% CI 9.7, 13.5); the prevalence of accelerated silicosis (<10 years since exposure) was 1.5% (95% CI 0.8, 2.2). Prevalence was 36.0% (95% CI 25.9, 46.2) among ex-miners and 8.0% (95% CI 3.0, 16.6) among persons who pan mine tailings. Risk increased in a stepwise manner with measures of silica exposure. Reported “Never” water use and TB treatment prior to starting to mine were associated with higher odds of silicosis.

**Conclusions:** Despite limitations of representativeness, silicosis was common among current miners and ex-miners and, for the first time, was demonstrated among persons who pan mine tailings. Water suppression is a cheap, targetable intervention that warrants evaluation in a clinical trial.

**What is already known on this topic?:** Silicosis is common among small-scale miners, but existing studies rarely assess sample representativeness, most exclude ex-miners and allied workers, and say little about exposure-response in this high-intensity, short-latency workforce. The effect of water suppression has never been reported in this population.

**What this study adds:** We screened 1121 Tanzanite miners, 93 ex-miners and 127 community members for silicosis. Selection-weighted silicosis prevalence among current miners was 13.4%, broadly similar to the unweighted prevalence of 11.6%. Silicosis prevalence was 36% in ex-miners and was found for the first time among persons who pan mine tailings (8% prevalence). Risk rose steeply with years of work and cumulative silica exposure. Working in mines that never used water and reported TB treatment *before* mining were associated with a higher risk of silicosis.

**How this study might affect research, practice or policy:** Silicosis screening among small-scale miners should include ex-miners and workers who pan mine tailings. Water suppression is a feasible and relatively affordable dust reduction intervention that should be tested in a trial. The possibility that TB potentiates silicosis requires further investigation.

## Introduction

Silicosis is an incurable fibrotic lung disease caused by exposure to respirable crystalline silica (RCS) [1]. There are an estimated 50 million small-scale miners globally 1.5 million, of whom work in Tanzania [2]. Reported silicosis prevalence among small-scale miners ranges between 9 and 79% [3–6]. In Mererani, the location of this study, silicosis prevalence among drill operators was 30% (99/330) [7].

Several issues limit understanding of the burden of silicosis among small-scale miners. Only one previous study reported using a representative sampling strategy; no study has evaluated sample representativeness [3,7]. In four of six reviewed small-scale miner studies, the mean or median duration of onset of silicosis since starting work was equal to or less than 5.6 years [3]. Accelerated silicosis (diagnosed within 10 years of silica exposure) is associated with substantial morbidity and mortality [8]. Despite high prevalences of silicosis in retired/ex-miners [9,10], most studies include only active miners. To our knowledge, no studies among small-scale miners have investigated the risk of silicosis in allied workers, for example among persons who pan mine tailings. Finally, dose-response meta-analyses of cumulative silica exposure and chronic silicosis may not generalise to high-intensity, short-latency populations, such as small-scale miners [1,11].

Two further questions are of practical importance. First, although effective and relatively cheap (∼$5000 USD set up cost per mine) water suppression interventions have been piloted in small-scale mining [12–14], the association between water suppression and silicosis has not been described. Second, the increase in risk of TB among individuals who are silica-exposed and those with silicosis is well recognised [15]; whether TB may in turn potentiate the effect of silica exposure is unknown.

In this study, we estimated the prevalence of silicosis among current miners, ex-miners and persons who pan mine tailings in Mererani. We then associated silicosis risk with exposure duration and, using non-linear methods, estimated a dose-response relationship between estimated cumulative silica exposure and silicosis risk. We also investigated the association of silicosis with reported water suppression and with previous TB.

## Methods

### Study design and setting

This cross-sectional screening programme included a nested cohort of miners with <10 years exposure (cohort not reported here). The Tanzanite mines are within a 10 km² area adjacent to the town of Mererani, Tanzania. The number of active mines and miners is unknown and estimates vary widely [16,17]. We therefore manually created a sampling frame, mapping on foot every active, small-scale mine (14th– 28th February 2024) and requesting a categorical estimate of the number of active miners. Of 195 open mines identified, 185 (95%) provided a size category, from which we estimated a total of approximately 6500 miners (Supplement 1).

Screening took place between 11th and 24th March 2024 using a mobile screening truck positioned inside the mining area within walking distance of the mines. Following community sensitisation, miners, ex-miners and community members, who included a mixture of unexposed individuals and those who pan mine tailings (who had never mined), were enrolled consecutively and, for a stratified random sample of cohort mines, by scheduled visits. Detailed methods are in Supplement 1. Fifty-nine additional, cohort participants were screened at Kibong’oto Infectious Diseases Hospital (KIDH; now Tanzania Infectious Disease Institute) in June 2024.

### Participants

Inclusion criteria for the cross-sectional study were age ≥18 years, ability to provide informed consent, and being either a miner (anyone working within a mine camp), ex-miner or a community member (all individuals not directly involved in mining, living in or around Mererani). Although all miners from cohort mines were invited, the cohort only enrolled miners with 10 or fewer years work duration.

### Procedures

Trained staff electronically administered a Swahili questionnaire (entered into REDCap) covering current mine, years worked, job roles, water spraying, smoking, previous TB, HIV, WHO four-symptom TB screen and socioeconomic status (Equity Tool) [18,19].

All miners and ex-miners were offered a posterior-anterior digital CXR; community members were offered if exposed to silica or symptomatic. Pseudo-anonymised images were read by two readers using a proforma based on the 2022 International Labour Organization (ILO) classification [20] with additional sections for TB and post-TB changes [21,22]. Given inter-reader variability [22] and differing reader experience (Reader A [DR], member of 2022 ILO Classification revision committee; Reader B [PH], ILO-trained), Reader A’s results were used for the primary analysis.

Sputum was tested with Xpert Ultra (pooled 4:1; positive pools rerun individually). “Microbiological TB” was a positive Xpert Ultra or Mycobacteria Growth Indicator Tube (MGIT) culture. “Trace” results counted as positive if previous treatment ended over two years earlier and there were recent symptoms or compatible radiology [23]. “Clinical TB” was treatment started based on symptoms and/or radiology without microbiological confirmation. The clinical reference standard included either Microbiological or Clinical TB [24]. HIV status combined self-report (positive on treatment or negative test in last 3 months) and voluntary counselling and testing among the remainder.

### Definitions

Silicosis was defined as the presence of ILO ≥1/0 small opacities or any large opacities. Major category was defined as per ILO criteria [20]. Accelerated silicosis was defined as silicosis with less than 10 years since starting work. “High” intensity of dust exposure included a miner who had ever reported working as a driller or blaster; “Low” included carriers, managers, security and any other job roles. Cumulative RCS exposure was estimated for each participant as the sum, across job roles, of whole-year equivalents worked × a factor relating their work pattern to a standard year (270 days of 8 hours) × the time-weighted average silica concentration for the role. We ascribed time weighted averages (TWA) of 2.4 mg/m³ and 1 mg/m³ to high and low dust zones respectively. These were conservatively chosen based on values from the three published exposure studies in Mererani [12,25,26]. Further details are in Supplement 2.

### Statistical analysis

Silicosis prevalence was calculated using the denominator of participants with readable CXRs. To adjust for selection bias among current miners, we used inverse probability weights derived from our sampling frame (detailed description in Supplement 3) to calculate weighted prevalence. Bootstrapped 95% confidence intervals were calculated for miner estimates; for all other estimates we used the Wald normal approximation or exact Clopper-Pearson intervals. Inter-reader CXR agreement was assessed using Cohen’s kappa.

We developed two causal models, represented by directed acyclic diagrams in Supplement 4. In the primary analysis, we modelled the association between (categorised) years of work and silicosis using logistic regression, adjusted only for dust zone, and stratified by miner and ex-miner status. Due to evidence of digit preference, we limited the higher range of each category, such that five years was placed in the 5–9 category. We chose not to adjust for age, because of its collinearity with years of work (Pearson’s correlation coefficient 0.60 among active miners) and the absence of calendar-period effects. In the secondary analysis, cumulative RCS exposure was modelled using a restricted cubic spline (default knots [27]); because the healthy worker effect may cause prevalence to attenuate at higher exposures, a flexible relationship was allowed. Weights were not applied in modelling, assuming the exposure-response relationship was independent of selection. Overall, few data were missing; mine size and years of work were logically imputed and multiple imputation was used for the remainder (Supplement 3).

Among current miners, we investigated the effect of reported water suppression and tested for interaction with years of work and cumulative exposure using the likelihood ratio test. In a post hoc, exploratory analysis we tested whether previous TB may be an independent risk factor for silicosis by classifying the year of the most recent TB treatment as *before* or *after* the start of mining.

Six sensitivity analyses were performed among miners: (1) adjustment for cigarette and cannabis smoking; (2) an ILO cut-off of ≥1/1; (3) exclusion of active TB; (4) Reader B’s classification; (5) exclusion of CXRs with technical defects; and (6) restriction to participants with ≥10 years latency. Analyses were performed in R version 4.4.3; all questionnaires and code are available at https://github.com/pjhowlett/phd.

### Ethics

Favourable opinions were received from KIDH (KNCHREC/00075/2023), the Tanzanian National Institute for Medical Research (NIMR/HQ/R.8a/Vol.IX/4424) and the Imperial College Research Ethics Committee (22IC7870). The study was registered at ClinicalTrials.gov (NCT06403800).

## Results

### Study participants

A total of 1348 participants attended screening, representing approximately 17% of all current miners (1121/6500) (Supplement 5). Of these, six declined consent and one was excluded, leaving 1341 participants: comprising 279 (21%) cohort miners, 842 (63%) cross-sectional miners, 93 (7%) ex-miners and 127 (9%) community members. Of community members, 77 (61%) panned mine tailings. Forty-eight (4%) had no CXR, due to clinical indication or machine failure on day one; nine (1%) CXRs were unreadable.

Almost all (99%) miners and ex-miners were male, compared with 44% of community members (Table 1). Median ages were 31, 40, 49 and 50 years among cohort miners, cross-sectional miners, ex-miners and community members, respectively. Median duration of mine work was 4 years (IQR 2, 7) in cohort miners, and 10 years in both cross-sectional miners (IQR 4, 20) and ex-miners (IQR 5, 18). Median cumulative silica exposure was 28.3 mg/m³-years (IQR 13.1, 47.1) among ex-miners, 21.0 mg/m³-years (IQR 8.4, 40.4) among cross-sectional miners and 8.0 mg/m³-years (IQR 3.9, 15.4) among cohort miners (Supplement 6). Previous TB was reported by 39% of ex-miners and 14% and 4% of cross-sectional and cohort miners. Current cannabis smoking was more common than current cigarette smoking among both miners (31% vs 21%) and ex-miners (28% vs 13%). Among current miners, 77% reported completing education at primary level or below. Water suppression was reported as “Never” among 130 (12%) and “Always” among 212 (20%). Community member details are presented in Supplement 7.

**Table 1.** Characteristics of study participants.

|  | **Cohort miner (N=279)** | **Cross-sectional miner (N=842)** | **Ex-miner (N=93)** | **Community (N=127)** | **Total (N=1341)** |
|---|---|---|---|---|---|
| **Age, median (Q1, Q3)** | 31.0 (25.0, 39.5) | 40.0 (32.0, 48.0) | 49.0 (42.0, 57.0) | 50.0 (43.0, 62.0) | 40.0 (30.0, 48.0) |
| **Sex** |  |  |  |  |  |
| Male | 279 (100%) | 837 (99%) | 92 (99%) | 56 (44%) | 1264 (94%) |
| Female | 0 (0%) | 5 (1%) | 1 (1%) | 71 (56%) | 77 (6%) |
| **Years of mine work, median (Q1, Q3)** | 4.0 (2.0, 7.0) | 10.0 (4.0, 20.0) | 10.0 (5.0, 18.0) | – | 8.0 (3.0, 15.0) |
| Missing | 0 | 13 | 0 | – | 140 |
| **Current job role** |  |  |  |  |  |
| Driller | 131 (48%) | 361 (43%) | 57 (61%) | – | 549 (42%) |
| Blaster | 26 (10%) | 116 (14%) | 18 (19%) | – | 160 (12%) |
| Carrier | 71 (26%) | 116 (14%) | 4 (4%) | – | 191 (14%) |
| Other | 43 (16%) | 238 (29%) | 14 (15%) | – | 295 (22%) |
| Missing | 8 | 11 | 0 | – | 19 |
| **Mine size** |  |  |  |  |  |
| 0–25 | 40 (14%) | 130 (17%) | – | – | 170 (16%) |
| 26–100 | 70 (25%) | 238 (31%) | – | – | 308 (30%) |
| >100 | 169 (61%) | 396 (52%) | – | – | 565 (54%) |
| Missing | 0 | 78 | – | – | 298 |
| **Previous TB** |  |  |  |  |  |
| Yes | 10 (4%) | 114 (14%) | 36 (39%) | 8 (6%) | 168 (13%) |
| No | 264 (96%) | 707 (86%) | 56 (61%) | 116 (94%) | 1143 (87%) |
| Missing | 5 | 21 | 1 | 3 | 30 |
| **HIV status (combined)** |  |  |  |  |  |
| Positive | 6 (2%) | 29 (4%) | 2 (3%) | 15 (14%) | 52 (4%) |
| Negative | 256 (98%) | 760 (96%) | 77 (97%) | 94 (86%) | 1187 (96%) |
| Missing | 17 | 53 | 14 | 18 | 102 |
| **Tobacco smoking status** |  |  |  |  |  |
| Current | 36 (13%) | 195 (24%) | 12 (13%) | 3 (2%) | 246 (19%) |
| Ex-smoker | 56 (21%) | 220 (27%) | 38 (41%) | 22 (17%) | 336 (25%) |
| No | 181 (66%) | 412 (50%) | 43 (46%) | 102 (80%) | 738 (56%) |
| Missing | 6 | 15 | 0 | 0 | 21 |
| **Education level** |  |  |  |  |  |
| Pre-primary | 39 (14%) | 114 (14%) | 20 (22%) | 35 (28%) | 208 (16%) |
| Primary | 166 (60%) | 528 (63%) | 59 (66%) | 77 (61%) | 830 (62%) |
| ≥ Secondary | 72 (26%) | 194 (23%) | 11 (12%) | 14 (11%) | 291 (22%) |
| Missing | 2 | 6 | 3 | 1 | 12 |
| **Reported water use** |  |  |  |  |  |
| Never | 24 (9%) | 106 (13%) | - | - | 130 (12%) |
| Rarely | 103 (38%) | 276 (33%) | - | - | 379 (34%) |
| Often | 93 (34%) | 278 (33%) | - | - | 371 (34%) |
| Always | 50 (19%) | 171 (21%) | - | - | 221 (20%) |
| Missing | 9 | 11 | 93 | 127 | 240 |
| **Socio-economic status (quintile)** |  |  |  |  |  |
| 1 (Poorest) | 87 (31%) | 136 (16%) | 26 (28%) | 47 (37%) | 296 (22%) |
| 2 | 51 (18%) | 176 (21%) | 13 (14%) | 20 (16%) | 260 (19%) |
| 3 | 79 (28%) | 264 (31%) | 28 (30%) | 25 (20%) | 396 (30%) |
| 4 | 49 (18%) | 163 (19%) | 17 (18%) | 26 (20%) | 255 (19%) |
| 5 (Richest) | 13 (5%) | 103 (12%) | 9 (10%) | 9 (7%) | 134 (10%) |

### Chest X-ray reading

Among 1284 readable CXRs, the readers disagreed on 151 (12%); mostly (133, 10%) where Reader B diagnosed silicosis and Reader A did not. Of these, Reader A categorised 27/133 (20%) as 0/0 or 0/1. Cohen’s kappa was 0.60 (Supplement 8).

### Silicosis prevalence

Unweighted silicosis prevalence among current miners was 11.6% (126/1083; 95% CI 9.7, 13.5), rising to 13.4% (95% CI 11.1, 16.0) after inverse probability weighting. Prevalence was 36.0% (31/86; 95% CI 25.9, 46.2) among ex-miners and 8.0% (6/75; 95% CI 3.0, 16.6) among individuals who panned mine tailings; five of the six silicosis cases were women and two reported fewer than 10 years work. With an ILO ≥1/1 cut-off, unweighted prevalence was 10.7% (95% CI 8.9, 12.6) among miners and unchanged among ex-miners. Unweighted accelerated silicosis prevalence among miners was 1.5% (16/1083; 95% CI 0.8, 2.2). Among miners with <10 years work exposure and any latency prevalence rose to 2.1% (23/1083; 95% CI 1.4, 3.1). Among ex-miners, silicosis prevalence among individuals with <10 years work exposure (regardless of latency) was 9.3% (8/86; 95% CI 4.1, 17.5). Major category 3 silicosis was reported in 4.5% (49/1083; 95% CI 3.3, 5.8) of miners and 18.6% (16/86; 95% CI 10.4, 26.8) of ex-miners. Prevalence was identical when cohort status was included in the weighting.

Miners from small (0–25 miners) mines contributed 26% of silicosis cases but 16% of the sample. Compared with those from large (>100 miners) mines, they had worked longer (median 10 vs 6 years), more often worked in high dust zones (63% vs 54%), reported more previous TB (21% vs 7%) and more often never used water (26% vs 7%).

Among all participants, microbiological TB prevalence was 59/1341 (4.4%); a further 7/1341 (0.5%) cases of clinical tuberculosis were diagnosed (TB description is presented elsewhere). Among cases for whom radiology and sputum analyses were complete, silicosis, TB and self-reported previous TB overlapped substantially (Figure 1); only 25/61 (41%) of TB cases occurred without either other risk factor.

**Figure 1.**
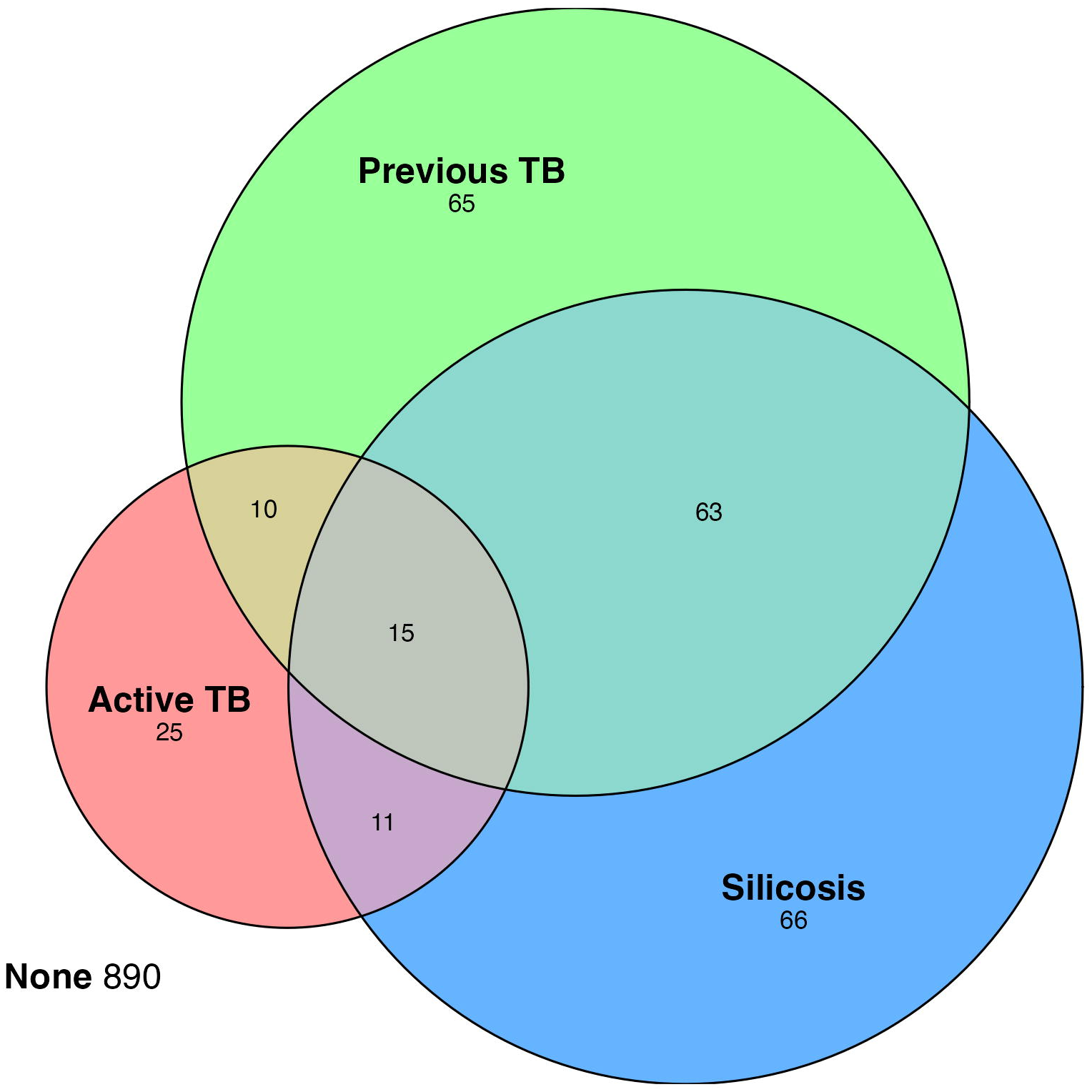
Euler diagram of miner and ex-miner participants with silicosis, previous TB and active TB (complete cases only, n=1145). Active TB represents the clinical reference standard – both microbiological and clinical cases.

### Years of work and silicosis

Among miners, silicosis risk increased stepwise with years of work (Figure 2), from 10/367 (2.7%) at <5 years to 62/206 (30%) at ≥20 years; higher major categories became more frequent. Ex-miners showed a similar pattern with 16/20 (80%) having silicosis at ≥20 years.

**Figure 2.**
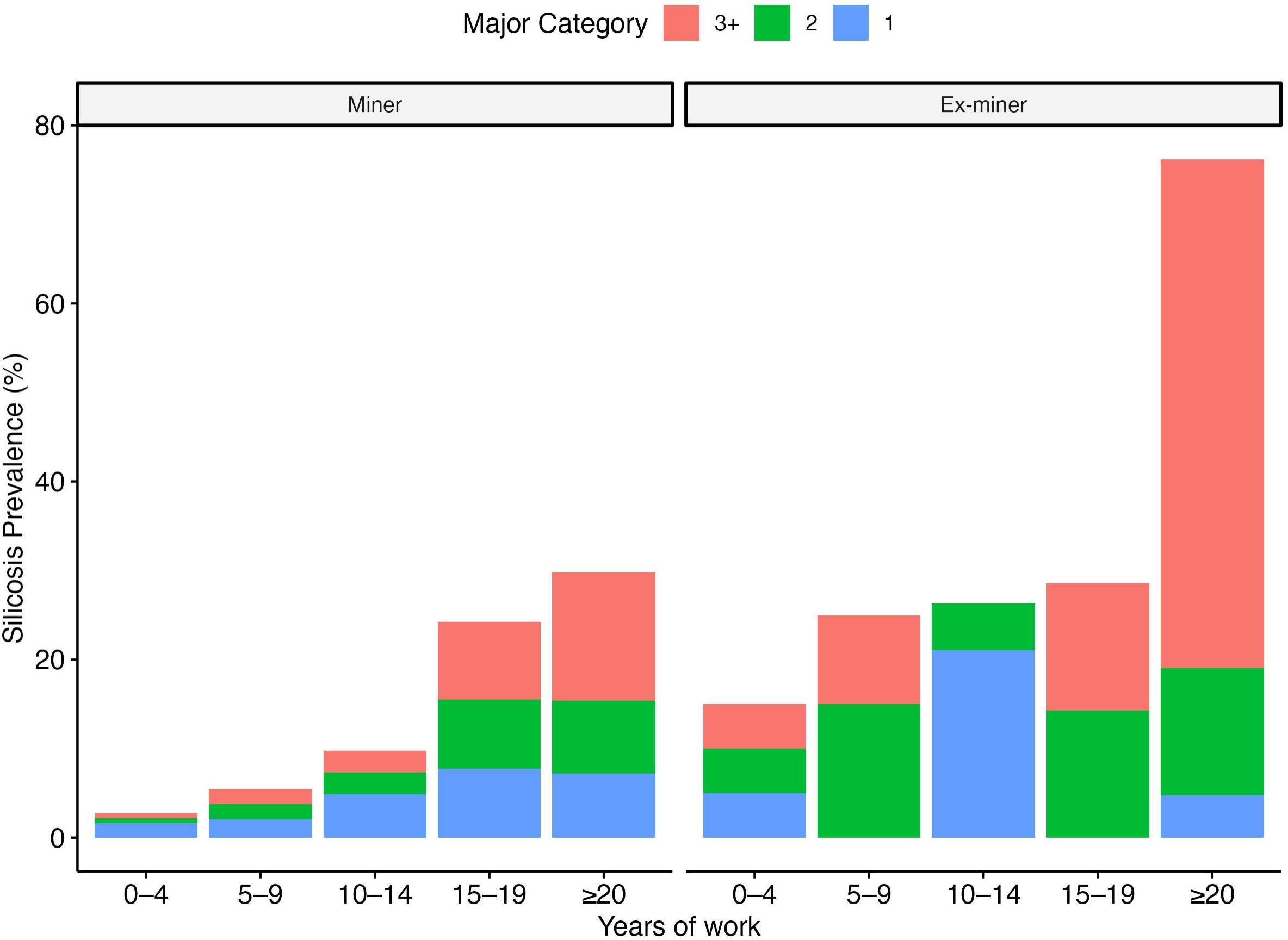
Bar chart of silicosis prevalence by years of work, stratified by miner and ex-miner status, coloured by ILO major category (Miners n=1071, ex-miners n=86).

After adjusting for dust zone and compared with 0–4 years of exposure, the odds of silicosis were 2.1 (95% CI 0.9, 4.8), 3.9 (95% CI 1.7, 8.8), 11.3 (95% CI 5.2, 24.6) and 15.1 (95% CI 7.6, 30.3) for 5–9, 10–14, 15–19 and ≥20 years, respectively (Table 2). High dust zone was not associated with silicosis (aOR 1.0, 95% CI 0.7, 1.5). Among ex-miners, although confidence intervals were wide, odds were approximately double the reference between 5–19 years then rose sharply at ≥20 years exposure (aOR 18.1, 95% CI 3.7, 88.6).

**Table 2.** The odds ratios and predicted probabilities of silicosis (defined as ILO >= 1/0) according to number of years worked. Reference category of 0-4 years, among miners (n = 1083) and ex-miners (n = 86). Imputed data set is used and individuals with no CXR not included, hence denominators differ marginally from Figure 2. Odds ratios are adjusted for dust zone, while predicted probabilities are in the (mode) “High” dust zone exposure.

| Years of work | Total | No silicosis | Silicosis | Adjusted odds ratio of silicosis (95% CI) | Predicted probability of silicosis (95% CI) |
|---|---|---|---|---|---|
| Miners |  |  |  |  |  |
| 0-4 years | 365 | 355 (97%) | 10 (3%) | 1 (reference) | 0.03 (0.01, 0.04) |
| 5-9 years | 241 | 228 (95%) | 13 (5%) | 2.1 (0.9, 4.8) | 0.05 (0.02, 0.08) |
| 10-14 years | 163 | 147 (90%) | 16 (10%) | 3.9 (1.7, 8.8) | 0.10 (0.05, 0.15) |
| 15-19 years | 104 | 79 (76%) | 25 (24%) | 11.3 (5.2, 24.6) | 0.24 (0.16, 0.33) |
| >=20 years | 210 | 148 (70%) | 62 (30%) | 15.1 (7.6, 30.3) | 0.30 (0.23, 0.37) |
| Ex-miners |  |  |  |  |  |
| 0-4 years | 20 | 17 (85%) | 3 (15%) | 1 (reference) | 0.13 (-0.02, 0.28) |
| 5-9 years | 20 | 15 (75%) | 5 (25%) | 1.9 (0.4, 9.3) | 0.24 (0.05, 0.43) |
| 10-14 years | 19 | 14 (74%) | 5 (26%) | 2 (0.4, 10) | 0.25 (0.05, 0.44) |
| 15-19 years | 7 | 5 (71%) | 2 (29%) | 2.3 (0.3, 17.6) | 0.27 (-0.06, 0.6) |
| >=20 years | 20 | 4 (20%) | 16 (80%) | 18.1 (3.7, 88.6) | 0.79 (0.61, 0.97) |

In the sensitivity analyses (Supplement 9), the effect of years of work was robust to adjustment for smoking and cannabis (ex-smoker aOR 1.6, 95% CI 1.0, 2.5; cannabis aOR 0.7, 95% CI 0.4, 1.1), an ILO ≥1/1 cut-off, restriction to acceptable-quality images and exclusion of active TB. Restricting to workers with ≥10 years latency attenuated odds at higher categories because the risk in the reference group was higher (≥20 years aOR 2.3, 95% CI 0.6, 8.1). Using Reader B’s silicosis results slightly attenuated odds at longer durations.

### Cumulative silica exposure and silicosis

Among miners, the relationship between cumulative silica exposure and silicosis appeared sigmoidal, rising steeply between approximately 10 and 50 mg/m³-years before plateauing (Supplement 10). Relative to 4 mg/m³-years (equivalent to 40 years at a TWA exposure of 0.1 mg/m^3^), odds ratios were 0.83 (95% CI 0.36, 1.90) at 2, 1.74 (95% CI 1.17, 2.6) at 10 and 15.31 (95% CI 11.5, 20.4) at 60 mg/m³-years. Among ex-miners the relationship was more linear, rising most beyond 60 mg/m³-years.

### Water suppression

Compared with “Never”, any reported water use was associated with approximately 50% lower odds of silicosis after adjustment for years of work (Supplement 11). There was weak evidence of effect modification between water and years of work (p = 0.11); predicted probabilities of silicosis at 0–4 years were 13% (95% CI 0, 25) for “Never” versus 1–3% for other categories (Figure 3).

**Figure 3.**
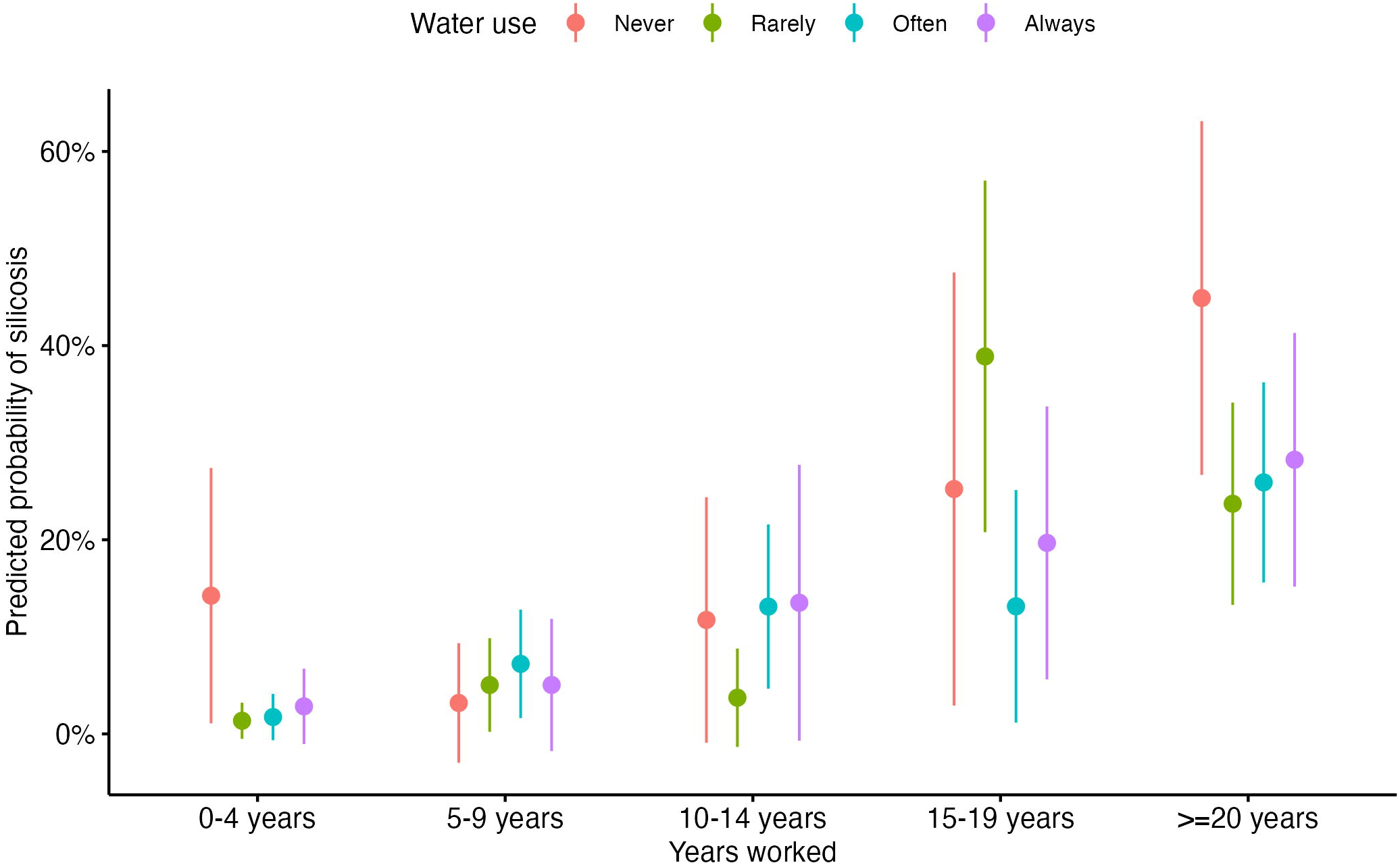
Predicted probabilities of silicosis at increasing years of work, stratified by reported water use in mine. Probabilities presented are in the mode categories of large mine size (> 100 miners) and high dust zone category. (n = 1083)

### Previous TB

Silicosis prevalence was 40% (8/20) among miners and ex-miners last treated for TB *before* mining, 53% (70/132) among those treated *after* starting mining, and 7.8% (77/992) among those with no previous TB (Supplement 12A). *Pre-mining* TB occurred a median of 18 years (range 4–34) before mining began, and Reader A identified possible or probable post-TB lung disease in all eight individuals. Compared with no previous TB and after adjustment for years of work, dust zone and water use, the odds of silicosis were 8.0 (95% CI 2.5, 25.7) for TB *before* mining and 6.3 (95% CI 3.9, 10.3) *after* starting mining (Supplement 12B).

## Discussion

Although silicosis is known to be common among small-scale miners, it has not been characterised in detail. Among small-scale Tanzanite miners, after inverse probability weighting, silicosis prevalence was 13.4% (95% CI 11.1, 16.0), slightly higher than the unweighted prevalence of 11.6%. The difference was largely due to the higher prevalence of silicosis among under-represented miners from smaller mines. However, our findings suggest that differential selection bias in screening studies of small-scale miners may be modest. In keeping with other small-scale mining populations, prevalence among ex-miners was significantly higher at 36% [9,10].

The prevalence of accelerated silicosis among current miners was relatively low (1.5%). This rose to 2.1% among miners and 9.3% among ex-miners with <10 years work (but any latency). The accelerated phenotype is expected to be associated with aggressive and disabling disease [8]. Also concerning with respect to clinical impact, major category 3 disease was common among miners (4.5%) and ex-miners (18.6%), particularly those with longer work exposures.

For the first time, we report silicosis, at a prevalence of 8%, among persons who pan mine tailings. Five of the six cases were among women and the broad spread of ILO categories is not suggestive of misclassification. Observation of their work showed substantial dust exposure as each grade of tailings is sequentially sifted, making work-related silicosis plausible. Anecdotally, several hundred people do this work in Mererani, with implications for similar tasks such as dry gold panning or rock grading.

Silicosis prevalence (11.6%) among current miners was in the lower range of previously reviewed studies (9–79%) [3–6] and lower than among rock drillers in Mererani (30%) [7]. The disparity is more substantial than expected through selection of rock drillers alone, particularly as we found little association with high dust intensity roles. Reader B reported silicosis more frequently than Reader A; anecdotally, both reporters were more conservative than local reporting. The variability highlights the potential for differential CXR misclassification. A lack of trained and experienced CXR readers for silicosis, combined with the known reduced sensitivity of CXR (compared to CT/autopsy) and high prevalences of active and previous TB, highlights the potential impact and scalability of artificial intelligence-supported reporting [22,28].

Silicosis risk rose steadily with exposure and was higher among ex-miners than current miners (80% vs 30% with 20 or more years of work). Among current miners only, risk attenuated at the highest exposures, as repeatedly noted in dose-response studies [1]. This may reflect a healthy worker effect or self-selection of symptomatic ex-miners, as well as over-estimation of exposure or biological saturation at higher ranges [29]. Results were robust to sensitivity analyses including varying the ILO and CXR quality cut-offs, and excluding active TB.

Our cumulative exposure estimates are several-fold higher than in other large-scale miner cohorts [30]. Although intensities were conservatively drawn from three local studies [12,25,26], exposure over-estimation remains possible as measurements were sparse and the job exposure matrix coarse. However, our exposure-adjusted prevalence is clearly much lower than large scale miner cohorts. For example, 83% at 3 mg/m³-years among Colorado hardrock miners [31] versus 2% at 0–9 mg/m³-years. This raises the interesting paradox of why, in very high exposure setting such as this study or artificial stone cutting [32], exposure-adjusted prevalence is not even higher? As highlighted earlier, adequate latency may not have been achieved. Alternatively, short-term, high-intensity exposure-response relationships could differ from long-term, low-intensity exposure [33]. Neither higher-intensity roles nor current smoking appeared to confound the relationship in our study [34], although residual confounding from fluid roles and oversimplified smoking measures is possible. However, smoking, including cannabis, remains common and should be addressed as a broader modifiable risk factor in any intervention package.

Current miners whose mine “Never” used water had approximately twice the risk of silicosis of those reporting any water use. The lack of gradient between levels of use may reflect variable interviewee interpretation of “Rarely” or “Often”, or that even a little water mitigates most risk; “semi-wet” drilling in Mererani reduced silica exposures by 90% [12]. To our knowledge, this is the first study to associate water suppression with reduced silicosis risk. The differences apparent after few years of exposure suggest that a trial among high-risk workers could show measurable effects sooner than expected.

Silica exposure and silicosis increase TB risk [15] but TB may also potentiate the effect of silica. We found miners treated for TB before mining had approximately eight times the odds of silicosis compared to those never reporting TB. Although recall bias and misclassification remain possible, the median duration of TB pre-mining was relatively long (18 years) and previous TB was identified on CXRs. A small, largely historical literature is supportive: silica-exposed tuberculin-positive guinea pigs developed excess lung destruction [35]; BCG-vaccinated Bulgarian miners had higher risks of silicosis and TB [36]; and prior TB has been associated with faster silicosis progression [37,38] and greater lung function loss among miners [39]. If true, it suggests that TB prevention would reduce silicosis incidence and severity, and silica exposure reduction would yield greater than expected benefits through positive feedback on both diseases.

The main limitation is potential selection bias from non-representative sampling, cohort inclusion and sampling only 17% of the estimated miner population. Despite efforts to quantify and adjust for imbalances, the study sample cannot be confidently considered representative. Our sampling frame was incomplete as 78/1083 (7.2%) of miners came from likely smaller, less-known or newer mines not identified in our sampling frame. We assumed the dose-response relationship was independent of selection bias and did not apply weights in modelling, which is in keeping with standard approaches [1,11]. Misclassification of exposure is likely; self-reported duration of work showed clear digit preference (accelerated silicosis prevalence would increase from 1.5% to 2.3% in miners by changing from <10 to <= 10 years since exposure), and cumulative exposure estimates rest on broad assumptions. Misclassification of diagnosis and staging occurs even between experienced readers; a third reader was unaffordable and future work with CT is needed. The water and previous TB analyses were exploratory and based on self-report. The previous TB analysis in particular is underpowered and cannot exclude residual confounding or recall bias. Finally, as a cross-sectional study, healthy worker bias is likely to influence study estimates.

In conclusion, silicosis was common among current and ex-miners in Mererani and was present among individuals panning mine tailings. Risk rose with cumulative exposure, was higher after previous TB, and was lower wherever water was used.

Water suppression is a cheap and targetable intervention that warrants evaluation in a clinical trial.

## Data Availability

All data produced in the present study are available upon reasonable request to the authors

https://github.com/pjhowlett/phd

## Supplement contents

- Supplement 1: Further study design detail
- Supplement 2: Estimation of cumulative respirable crystalline silica (RCS) exposure
- Supplement 3: Using inverse probability weighting to determine the representativeness of a sample of small-scale miners
- Supplement 4: Directed Acyclic Graph (DAG) of primary and secondary analysis
- Supplement 5: Flow diagram of study participants
- Supplement 6: Years worked (A) and cumulative RCS exposure (B) among cohort miners, cross-sectional miners and ex-miners
- Supplement 7: Characteristics of community members, by silicosis status
- Supplement 8: Two-by-two table of silicosis (defined by >= ILO 1/0) by Reader A and Reader B among readable CXRs, as defined by both readers (n=1284)
- Supplement 9: Table of coefficients of sensitivity analyses for current miners
- Supplement 10: Secondary exposure analysis – cumulative silica exposure odds ratios and predicted probabilities among miners and ex-miners
- Supplement 11: Odds ratios of silicosis following adjustment for water use and mine size
- Supplement 12: Risk of silicosis among categories of previous TB treatment

## Author contributions

PH – Conceptualisation, Data Collection, Analysis, Writing – original draft preparation.

BS - Conceptualisation, Data Collection, Writing – editing

EM, ID, AM, DR – Data Collection PC – Conceptualisation

OMK, JF, SM – Conceptualisation, Supervision, Writing – editing

