## Supplement 1 for "The prevalence and determinants of silicosis among current and ex-gemstone miners in Mererani, northern Tanzania: a cross-sectional study"

**Supplementary Methods 1: Further study design detail**

**1.1 Study population and setting**

The Tanzanite mines are adjacent to the town of Mererani, one of twelve wards of the Simanjiro District (Supplementary Figure 1.1) in the Manyara Region, close to where it borders the Kilimanjaro and Arusha regions. At the 2012 national census, Simanjiro had a population of 178,683, of whom 13,450 lived in Mererani ward [1]. Using 2022 census data [2], which show that the wider Manyara region population has increased by a factor of 1.36, the current estimated population of Mererani is at least 18,000. A list provided to our team in November 2023 by the regional mining office recorded 315 mining licences granted in Mererani, but the number of active mines was unknown. The Manyara Region Miners Association (MAREMA) estimated approximately 100 active mines in 2023 [3], while other published estimates range between 300 and 400 [4,5]. Published estimates of the number of miners vary considerably: recent studies suggest approximately 9,000, while earlier publications suggest 15,000, rising to 40,000 if processing is included [6–8].

**Supplementary Figure 1.1. Maps of Mererani mine location**

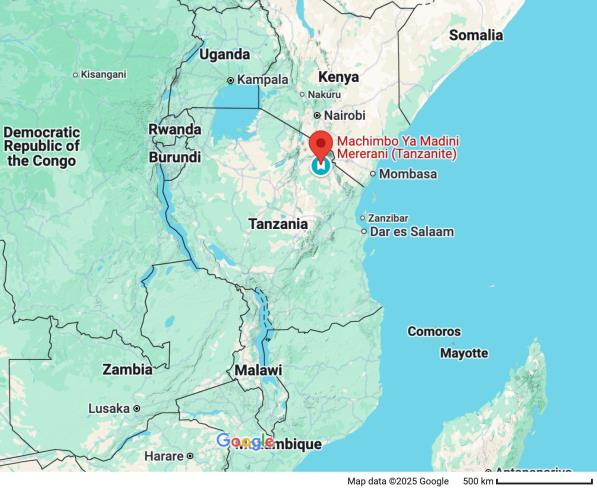

**A**

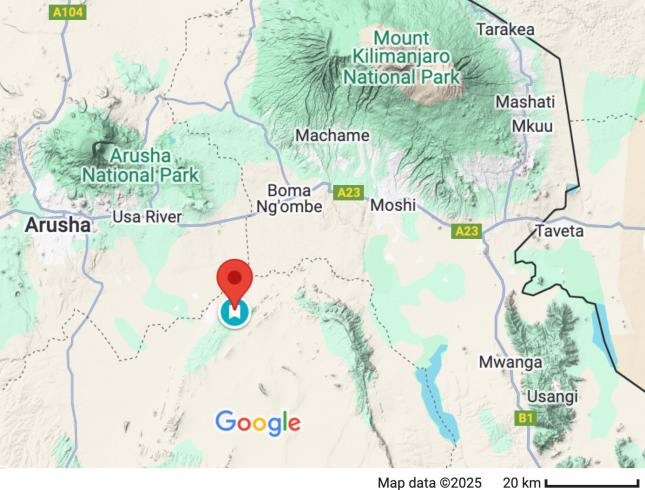

**B**

*Two Google Maps images showing the location of Mererani, marked with the red oval marker, in relation to (A) other countries in East Africa and (B) local landmarks, including Arusha city, Moshi town, Mt Kilimanjaro and Mt Meru, and, marked by the red cross, Kibong’oto Infectious Diseases Hospital (KIDH). Map data ©2025 Google. Imagery used under fair use for academic purposes.*

The 10 km² mining area is situated on a hillside and enclosed within a perimetry wall, built in 2018, with a single entry and exit point; the Tanzanian military and police provide security. The actual mine area is split into four concessions (blocks A–D; Supplementary Figure 1.2). Blocks A and C are reserved for larger-scale operations (neither in use at the time of writing); blocks B and D are reserved for small-scale operations. KIDH is approximately 50 km from the mining area (Supplementary Figure 1.1B). Occupational health services have been provided by the Occupational Health Services Centre (OHSC) at KIDH and, occasionally, by a mobile truck, both operated by KIDH since 2018. Since 2020, non-TB investigations (including CXR) and treatment incur user fees at the OHSC, whereas the truck is run when external funding is available (approximately a 1–3 day period every 12–24 months) and remains free. The only other public clinic, Mererani Health Centre, is approximately 9 km from the mine area and offers free TB diagnosis (Xpert only, no CXR) and treatment.

For this study, we used the mobile truck to screen from within the mining area, approximately equidistant and within easy walking distance of blocks B and D. Previous screening had taken place outside the gates, approximately 4 km from the mines. This was important because many miners rarely leave the close proximity of the mines and some do not leave at all. From conversations with miners and community health workers, miners may sleep at the mine head (often in provided accommodation), in Mererani town in lodgings or with their families, or, more rarely, commute from further away (for example, Arusha).

**Supplementary Figure 1.2. Map of the mines and peri-mining area**

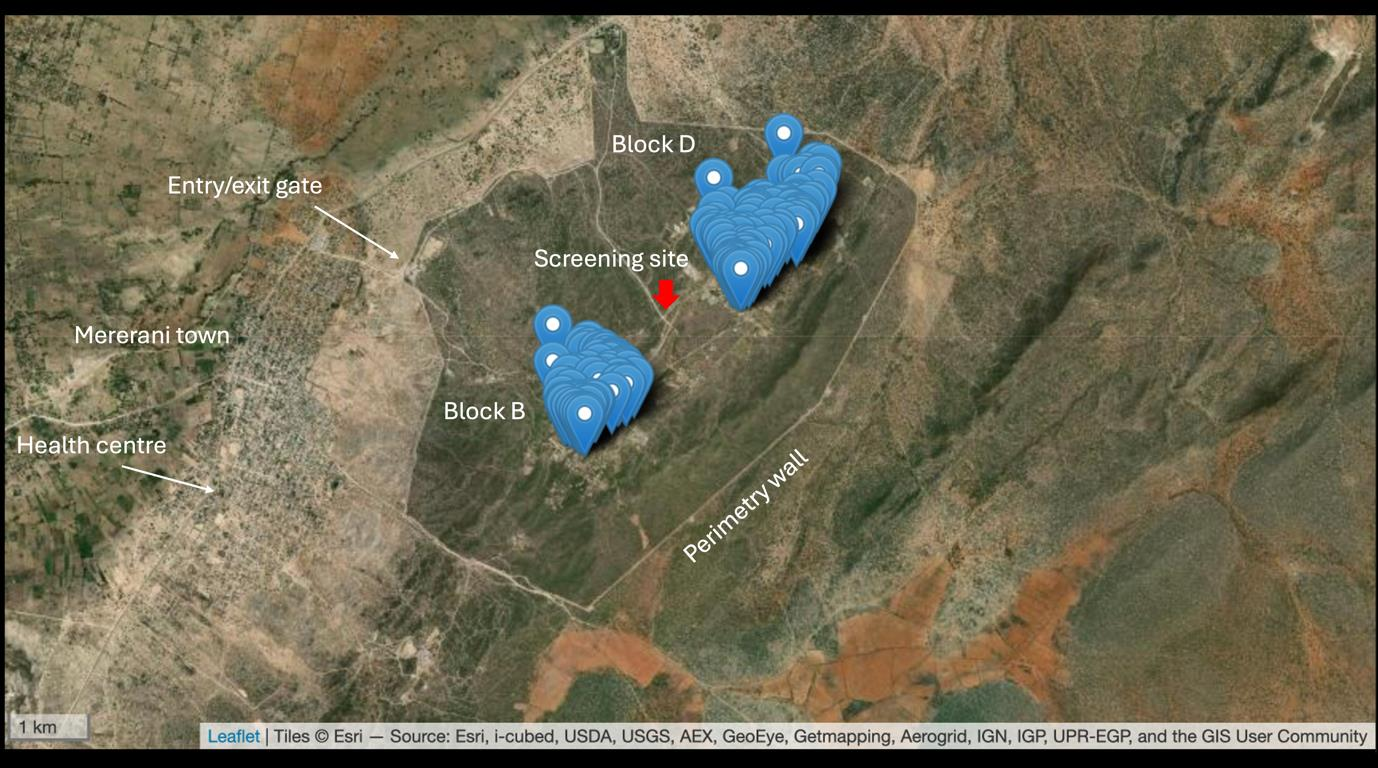

*The map is annotated with the blocks, perimetry wall and screening site. Blue markers indicate the locations of the 185 mines that provided geolocation data. A scale bar is shown in the bottom left of the map, indicating the density of mines and their distance from the entry/exit gate, town and health centre. Base map data © OpenStreetMap contributors (www.openstreetmap.org), licensed under the Open Database License.*

**1.2 Sampling frame**

Given the lack of clarity regarding the study population, and possible inaccuracies in available sampling frames (for example, which mines with licences are active), we manually created a sampling frame by mapping on foot every active mine, locating it by GPS and requesting a categorical approximation of the number of active miners from the mine manager. Categories were used because we felt managers would be more likely to engage and give accurate estimates if exact numbers were not requested. Mine managers gave verbal consent and could decline entirely or complete one or both of the questionnaire and GPS measurements. Between 14th and 28th February 2024, the team visited every mine in Blocks B and D. Name and size were recorded on Kobo Toolbox (categories: <10, 11–25, 26–50, 51–75, 76–100, 101–150, 151–200, >200 miners). GPS coordinates were taken with a Garmin GPSmap 62s or a smartphone.

Of 195 open mines identified, 185 (95%) provided a size category and 157/185 (85%) allowed GPS measurement; ten mines (5%) refused to provide any data. Mines were roughly evenly split between Block B (84/185, 45%) and Block D (101/185, 55%), with mines of different sizes spread within and between each block (Supplementary Figure 1.3). The most common size category was 11–25 miners (94/185, 51%), which also contributed the most miners (1,692). Few mines (4) employed over 200 miners, but they contributed substantially to the total. Of 90 mines geolocated with the GPS device, all were accurate to within at least 3 metres; for the remaining 67 mines, median accuracy was 9 metres (IQR 6, 12).

**Supplementary Figure 1.3. Locations of mines and distances (in metres) between the mines**

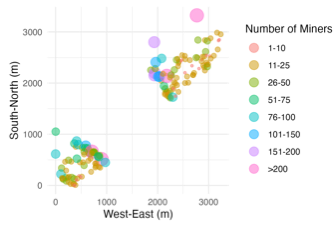

*Block D is in the north-east corner and Block B in the south-west corner.*

**Supplementary Table 1.1. Number of mines and estimated number of miners by mine size**

| **Mine size** | **Number of mines** | **Estimated number of miners** |
| --- | --- | --- |
| 1–10 | 29 | 145 |
| 11–25 | 94 | 1,692 |
| 26–50 | 35 | 1,330 |
| 51–75 | 9 | 567 |
| 76–100 | 7 | 616 |
| 101–150 | 4 | 500 |
| 151–200 | 3 | 525 |
| >200 | 4 | 1,000 |
| **Total** | **185** | **6,375** |

*The midpoint of each size category was used to estimate the number of miners, with 250 used for the >200 category.*

**1.3 Cohort sampling and eligibility**

A cohort study of silicosis progression was nested within the cross-sectional study. No longitudinal data are presented in the main paper, but the cohort contributed 279 of the 1,341 participants, so we describe its establishment. Aiming for 410 cohort participants, we used stratified random sampling by location (Block B or D) and mine size (small, <100 miners; large, >100 miners) to recruit miners with 10 or fewer years of mining experience from 23 mines. Each day during screening, two cohort mines were invited (aiming for approximately 40 cohort miners per day) and given preferential access; remaining capacity was used for other miners and community members on a first-come, first-served basis. Because of challenges in cohort recruitment, and in an attempt to improve representativeness, eligible participants from an additional four cohort mines (one large, three small), randomly selected from those with low attendance (<20%) in the original sample, were invited to a second screening event on 14th–16th June 2024, with bus transport to and from KIDH. Fifty-nine additional cohort participants were recruited in this way, and identical procedures were followed except that Xpert Ultra tests were run individually rather than pooled.

*Cohort inclusion criteria:* age ≥18 years; ability to provide informed consent; current miner working for one of the 23 cohort mines; male; mine work exposure starting <10 years ago; HIV positive or negative. *Exclusion criterion:* plans to move away from the area in the next 18 months. Cohort participants are followed by telephone at approximately 6 and 12 months (at 6 months, 279/279 were contacted), with a final face-to-face visit at 18 months.

**1.4 Sample size**

**Cohort.** The only estimate of silicosis prevalence in Tanzanite miners at the time of design was 30% (99/330) among rock drillers [9]. With no local data on disease progression, we used longitudinal studies of workforces with comparably high silica exposure, in which progression ranged from 32% over 16 months among slate pencil workers in India [10] to 52% over 2 years among sandblasters in the Gulf of Mexico [11] and 82% over 4 years among sandblasters in Turkey [12], figures close to those among the Hawk’s Nest tunnellers [13]. We conservatively estimated that 20% of Tanzanite miners would show progression over 18 months (one in three of the 30% with silicosis at baseline, plus 10% with incident disease). Using a normal approximation of the binomial model, a confidence interval of ±5%, α=0.05 and 95% power gives a sample size of 246. To account for mine clustering, using an intraclass correlation coefficient of 0.01 (higher than a published workplace ICC of <0.003 [14]), we applied a design factor of 1.49, giving 367, or 410 allowing for 10% loss to follow-up.

**Cross-sectional study.** In the protocol submitted for ethical clearance, we originally estimated 1,200 miners and 1,200 community members would be enrolled, based on perceived feasibility of a four-week screening programme at the mine gates. With an assumed silicosis prevalence of 20%, 1,200 miners could estimate prevalence to within ±2.6%; and for both groups (1,200 participants each), using prior prevalences of 6.1% and 7.9% in miners and community members respectively, to within ±1.5%. Because of insufficient funds, screening was reduced from four weeks to two and moved inside the mining area, making these figures, particularly for community members, unfeasible. We therefore aimed to recruit 1,200 participants, focused on miners: among 1,000 miners, silicosis prevalence could be estimated to within ±2.8% and TB to within ±1.5%. For community members, we were underpowered to estimate TB accurately (95% CI ±3.7%).

**1.5 Screening procedures**

**Questionnaire.** Following consent, participants completed a questionnaire administered in Swahili with exact wording by trained study staff (community health workers, nursing staff and doctors), with data entered directly into REDCap. The questionnaire was written in English and translated by a specialist medical translator, with repeated rounds of testing with patients at KIDH and study staff over one year. It took approximately 20 minutes for cohort participants and 5–10 minutes for cross-sectional miner and community participants. Occupational questions covered the mine in which participants currently worked, years worked, age at starting mining, the proportion of the year spent mining, and main current and previous job roles. Exposure and its control were assessed with subjective measures of face protection use and water spraying at work (each rated “Always”, “Often”, “Rarely” or “Never”) and of overall dustiness. Smoking, previous TB and HIV status were recorded, and socioeconomic status was assessed using the Equity Tool [15,16]. All participants received the WHO four-symptom screen for TB (current cough, fever, weight loss or night sweats), as applied by the Tanzanian National TB and Leprosy Programme [17].

**Chest radiography.** A single posterior–anterior digital CXR was performed for all miners and ex-miners regardless of symptoms, and for community members at risk of silicosis or TB, including those who pan mine tailings. Pseudoanonymised images were re-read after the screening programme by two readers using a standardised electronic proforma incorporating the 2022 International Labour Organization (ILO) classification [18], with additional sections for TB and post-TB changes [19,20]. Reader A (DR) has decades of experience in the application of the ILO guidelines; Reader B (PH) had screened over 500 images during proforma testing and had completed ILO reader training. Large discrepancies have been reported between even experienced readers [21]; given this, and the difference in training and experience between our two readers, we did not derive a consensus reading but instead performed a per-reader analysis, with the primary analysis using scores from Reader A.

**Sputum testing.** Sputum was tested for TB with Xpert Ultra. After discussion, and based on the experience of the laboratory team, we pooled sputum for Xpert Ultra at the screening site at a 4:1 ratio: samples from four individuals were pooled and, if flagged positive, retained samples were run individually to identify the positive sample(s). This choice was partly due to logistical challenges in returning samples to the KIDH laboratory and electricity supply problems at KIDH (meaning results might be invalidated or delayed), and was also standard laboratory procedure for outreach screening. It is supported by a systematic review in which, across two studies with 93 positive and 83 negative samples, 4:1 pooling had no false positives and a single false negative compared with individual testing [22]. In addition to cost savings, pooling improved turnaround times, so that in almost all cases participants received results on the same day, which has been shown to improve linkage to treatment [23]. Pooling was not used for the 59 additional cohort participants screened at KIDH. All positive results were linked to care through an onsite member of staff from Mererani Health Centre (at the screening site) or, at KIDH, through treatment initiation, referral and contact with the destination health centre. Sputum for culture was transported nightly in a cool box (2–8 °C target, with a temperature sensor) to the Kilimanjaro Clinical Research Institute for liquid culture in BD BACTEC MGIT.

**TB case definitions.** “Microbiological TB” was defined by a positive Xpert Ultra or MGIT liquid culture result. Xpert Ultra “Trace” results required particular caution in this population, in which previous TB was common: a trace result may reflect recurrent disease, but may also be a false positive arising from residual DNA after previous treatment. To balance these risks, trace results were considered true positives only if TB treatment had been completed more than two years previously and the participant had recent symptoms or compatible radiology [24]. “Clinical TB” was defined by compatible symptoms and/or radiological features leading to the prescription of TB treatment when sputum was unavailable or microbiological results were negative. A clinical reference standard comprised either Microbiological or Clinical TB [25].

**Adaptation of the TB protocol.** During screening, the challenges of diagnosing TB after an initial negative microbiological test became clear, with a risk of both false-positive diagnoses (possible over-treatment) and false negatives (possible under-treatment). We adapted the protocol to include a follow-up, repeat individual Xpert Ultra test for participants with a high-risk CXR (by consensus review of two study doctors) and a positive WHO symptom screen on follow-up. If positive, TB treatment was initiated; if negative with a high index of clinical suspicion, treatment was also initiated. Routine data were collected in line with Tanzanian national TB screening guidance [26].

**HIV status.** HIV status was determined by combining self-report with the results of onsite voluntary counselling and testing.

**Data merging.** All electronic databases were merged requiring two matching identifiers (study identification number and correct first initial); records failing this were discarded.

**1.6 Recruitment**

Of approximately 6,500 miners and an unknown number of community members, 1,348 were screened; six declined consent and one non-miner visiting for the day was excluded, leaving 1,341 participants (279 cohort; 842 cross-sectional miners; 93 ex-miners; 127 community members). CXR was completed by 1,293 (96%), Xpert Ultra by 1,088 (81%), HIV voluntary counselling and testing by 1,095 (82%), finger-prick CRP by 917 (68%) and Mtb culture sent for 275 (21%). The CXR machine was broken for the first day and a half of screening, so affected participants were recalled. Of 93 TB-negative participants with a high-risk CXR, 69 (74%) were contacted for symptom-based follow-up and 39 provided a sputum sample.

**1.7 Data management**

Primary data were entered by trained staff on password-protected tablets. Questionnaire data were entered into REDCap hosted on Imperial College London servers. Data were pseudoanonymised at recruitment with unique identifiers, and access to the linkage file was restricted to essential staff. Data were stored securely in open-source formats on Imperial College OneDrive, accessible only to core team members, and reviewed weekly for quality assurance during data entry. Imperial College (ISO 27001) mitigated risks of file corruption and loss through password protection, firewalls, antivirus software and daily server backups. A data sharing agreement between Imperial and KIDH was formalised before ethical approval, and a full data management plan was agreed with the Imperial College Data Management Team. GeneXpert results were transcribed from the National TB and Leprosy Programme laboratory logbook, with all positive results manually cross-checked against original electronic results by a second team member. HIV and CRP results were transcribed by a single team member.

**1.8 Community engagement**

Study stakeholders included miners; mine owners; the peri-mining community (including workers providing services to miners); miners’ families; local and regional healthcare staff; and local Ministry of Minerals representatives and security services. That this was the first screening programme allowed within the enclosed mine area is evidence of the efforts made to engage senior mine leadership. In large part, this was made possible by close collaboration with Mwitikio wa Kudhibiti Kifua Kikuu na Ukimwi Tanzania (MKUTA), a national organisation of ex-TB and HIV patients with an office in Mererani. Its team are all from the local area, many are ex-miners or relatives of miners, and they have extensive local knowledge and can access the mining areas at any time (external teams such as ours required permission for each visit). Many were trained community health workers, and all had experience of TB screening.

In the 12–18 months before screening, with MKUTA’s assistance, we arranged meetings with the Resident Mining Officer (the most senior Ministry representative in Mererani), the chairperson of MAREMA and staff at Mererani Health Centre. In the six months before the study, we contacted regional government offices to obtain permission and the regional National TB and Leprosy Programme coordinator, who agreed to attend. Creating the sampling frame, which involved walking to each mine and speaking with each manager, also provided an opportunity to sensitise this key group to the upcoming screening. Through MAREMA we gave cohort mine managers a schedule of screening visits; during screening, a MAREMA representative and study staff visited each cohort mine the evening before its scheduled attendance, and we kept a flexible schedule to respond to the needs of individual mines.

**References**

1.	National Bureau of Statistics. Tanzania 2012 Population and Housing Census. Dar es Salaam: National Bureau of Statistics; 2013.

2.	Ministry of Finance and Planning, National Bureau of Statistics Tanzania, Office of the Chief Government Statistician Zanzibar. Census of People and Housing 2022: Preliminary Results. Dodoma, Tanzania; 2022 Oct.

13.	Cherniack M. The Hawk’s Nest incident: America’s worst industrial disaster. New Haven: Yale University Press; 1986.
