## Supplement 2 for "The prevalence and determinants of silicosis among current and ex-gemstone miners in Mererani, northern Tanzania: a cross-sectional study"

**Supplement 2 – Using inverse probability weighting to determine the representativeness of a sample of small-scale miners**

**Abstract**

The prevalence of silicosis and tuberculosis among studies of small-scale miners is high. However, most studies present data from self-presenting miners attending screening programmes. This raises concerns regarding selection bias and internal generalisability. In this supplement, we describe the calculation of inverse probability weights (IPW) for current miners in a cross-sectional screening study of small-scale miners in Mererani, northern Tanzania, used to adjust silicosis prevalence for selection bias in the main paper.

A two-stage IPW approach was applied. First, individual-level weights were estimated to adjust for within-mine selection bias, based on the probability of attending from a high-attendance mine (defined as ≥75% attendance). Stabilised weights were truncated then assessed for discrimination and calibration using the area under the receiver operating characteristic curve, calibration plots and the Brier score. Second, mine-level weights were calculated, adjusting for complete non-attendance among some mines. Individual and mine-level weights were then combined. A sensitivity analysis was performed that additionally adjusted for the miner being from a cohort mine.

The median attendance of cohort mines was 20% (IQR 6, 47%) and 5/23 (22%) had zero attendees. Among the non-cohort, median attendance was 3% (IQR 0, 11%) and 65/172 (38%) had zero attendees. Smaller mines had a higher proportion of zero attendance than larger mines. As a result, the final IPWs were highest among miners from smaller mines. Applying these weights increased the estimated silicosis prevalence among current miners from 11.6% (unweighted) to 13.4%. Sensitivity analyses adjusting for participation in a nested cohort study had minimal impact on silicosis prevalence estimates.

Despite limitations regarding misclassification and the inclusion of a nested cohort sample, selection bias appears largely driven by reduced attendance from smaller mines. Future studies of similar populations should ensure a sampling frame is available and focus on ensuring a representative sample.

**Introduction**

A recent systematic review demonstrated that silicosis and tuberculosis (TB) prevalence are high among small-scale miners globally [1]. There are multiple potential sources of bias which contribute to the concern that these values may not be valid. These include misclassification of silicosis and tuberculosis, areas which have received relatively significant research attention [2,3]. Reduced external generalisability may have occurred due to the selection of study sites based on the concern that silicosis and/or TB was a problem. To the best of our knowledge, no attempts have been made to systematically sample small-scale mining sites to address this concern.

The same review identified internal generalisability as a potential source of bias in studies of silicosis and TB prevalence. Specifically, in 7/9 studies, selection bias may have occurred as data from self-presenting screening exercises were used. Among current miners, these studies reported a TB prevalence ranging 2.1-5.2% and a silicosis prevalence ranging 11-28% [4–9]. More recent studies and evidence from a compensation programme from India also presented data from self-presenting miners [10–12]. These studies also reported a high prevalence of TB and silicosis.

It is plausible that self-presentation could result in either over- or under-estimation of disease prevalence. Over-estimation may result from more active health seeking behaviours by more organised mines, which also have better preventative practices that reduce illness. A similar effect may be observed at an individual level, such as seen during community TB screening [13]. Alternatively, under-estimation may occur if sicker workers choose to attend screening events with the aim of identifying a possible cause of their symptoms. Regardless, no study among small-scale miners has made attempts to determine the representativeness of their screening strategy.

Where population-level information and representative data is available, inverse probability weighting can be used to adjust for potential selection bias [14–16]. This approach allows the estimation of individual-level weights based on observed characteristics that are considered to be associated with study participation. Participants who are less likely to be included in the sample, but more common in the underlying population, therefore contribute more to weighted analyses.

In the absence of a representative sampling strategy in our cross-sectional study, assessing the generalisability of screening findings was considered to add value to the analysis. Doing so would also provide insights into the validity of other studies which use screening data. Using information from the sampling frame of all active mines (main paper, Supplement 1), we therefore created inverse probability weights for current miner participants. These weights were then used to adjust silicosis prevalence estimates in the main paper.

Methods

**Missing data**

Across all study groups, twenty variables that had missing data were identified as required for weighting or subsequent modelling purposes. The missing data ranged from as few as 8 participants with missing education data to 78 miners from mines that were not recognised from our sampling frame, meaning their size was unknown. Mine size and years of work were logically imputed while the remainder were imputed using multiple imputation. All descriptive tables in the main paper and this supplement use unimputed data; missing values are presented within these tables.

Incorrectly categorised mine names were first manually cleaned to known sample frame mines (i.e. if the person doing data entry had not found the correct mine name in the extensive list but had written a recognised name, these were matched). Unknown mine names remained for 78 miners. On the logical assumption that these mines (which we either missed in our sampling frame, or perhaps, were present but known by different names) were likely to be smaller, the mine size was randomly distributed within the original mine size categories, such that 40% of missing values were in the 1-10 mine size group, 40% in the 11-25 mine size group and 20% in the 26-50 mine size group. The categorical value for number of years worked among miners and non-miners was also logically imputed, using the principle that if the value was missing (13 miners), it was equal to the age minus the reported age of starting mining.

The remaining missing data were handled using multiple imputation by chained equations, using the *mice* package in R [17]. Three separate levels of imputation were required: data that was missing from all participants; data missing from all current and ex-miners; and data missing from all current miners. Each dataset included predictors, some of which overlapped, and distinct variables to impute. For example, age was complete and was included as a predictor in all equations, while job role was missing for 19 miners and ex-miners and imputed only using data from these participant groups. Due to complexities in joining three levels over multiple chains and as relatively few data were missing, a single chain and default settings were used. Each level of imputation was then merged with original data to create a single imputed dataset for use in estimation of weighted values and for modelling purposes.

**Assessing generalisability of the sample**

**Miner generalisability**

A two-stage inverse probability weighting process was used. First, a weight was calculated based on the likelihood of a miner attending, compared with the general miner population. Second, a weight was calculated to adjust for how well mines of that size were represented at the screening programme. These weights were then combined to create an overall, individualised weight.

**Generalisability within mines**

To better understand whether miners who chose to attend had different characteristics from those who did not attend, we first compared key miner characteristics and outcomes according to quartiles of attendance of their respective mine. Then, to adjust for whether a miner had the same characteristics as those in the general population, we fitted a logistic regression model with the outcome of being a miner from a >=75% attendance mine and the exposure of pre-disease variables which may be associated with attendance [14,18]. We assumed that being a miner from a mine which had high (>=75%) attendance meant they were representative of the underlying population of miners.

Exposures included non-mine related variables that may predict being representative of the population or were strongly associated with either silicosis or TB outcomes: age (continuous, restricted cubic spline); work duration (continuous, restricted cubic spline); job role; previous TB; smoking history; HIV status; number of meals per day and socioeconomic status. Mine size (small - less than or equal to 50 miners or large - over 50 miners) was not included as an independent variable but was included as an interaction term for all included variables. This was due to the observation, during screening, of systematic differences between important variables according to size; smaller mines tended to have older workers who had accumulated more years of work in whom prior illness or disease was more frequent. We considered that the relationship between these variables and the likelihood of attendance may vary by mine size. The binary variable of size was used as there were no miners from medium sized mines in the high attendance group. Silicosis or TB outcomes and the effects of these variables (e.g. symptoms) were not included as these would bias weights. The directed acyclic graph (DAG) for the model is presented in Figure S2.1.

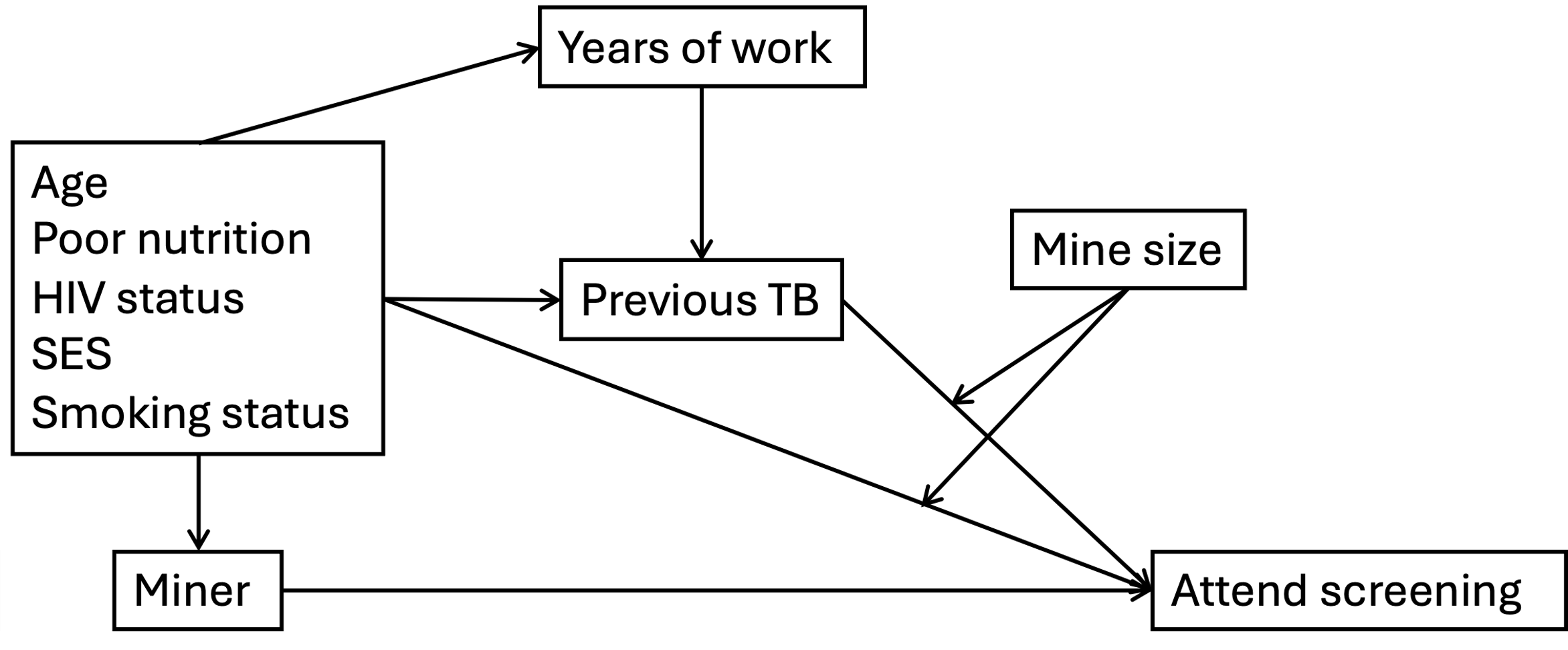

Figure S2.1. Directed acyclic diagram representing the within mine level selection bias. Mine size is an interaction term, placed on number of years of work, age and previous TB status. Variables presented as all pre-outcome variables. Adjustment on variables that may be caused by silicosis or active TB, such as symptoms, would bias weights; these are therefore not presented in the DAG.

For individual miners, we predicted probabilities (P_ind_) from this model and subsequently calculated inverse probability weights. To reduce the variance of the weights, we calculated stabilised inverse probability weights, IPW_ind_ [15,16,19], such that if the participant was in the high attendance group, the probability weight became equal to Pr(A=1)/ P_ind_, where Pr(A=1) was the overall proportion with high attendance in the sample. If they were not from a high attendance mine, the stabilised value was equal to (1- Pr(A=1))/(1- P_ind_). As a small number of very high individual weights were observed, the weights were truncated at the 2nd and 98th centiles [15,16].

To assess whether the model correctly predicted the outcome of high attendance, discrimination was assessed using the area under the receiver operating characteristic (ROC) curve, while calibration was evaluated by comparing predicted and observed probabilities of high attendance across deciles of risk using a calibration plot [20]. Overall predictive accuracy was quantified using the Brier score [20].

**Generalisability between mines**

Whilst the above analysis does allow for a stratum specific likelihood, according to mine size, between the determinants of attendance and the likelihood of being in the general mining population, it does not account for selection bias due to complete non-attendance by certain mines. Put more simply, a miner may be representative of a particular size of mine, but if there are few of that mine size in the sample, compared to many in the wider population, that miner is still under-represented in the sample.

We therefore calculated a second, mine-level weight to adjust for relative under or over sampling, with reference to the make-up of mines in the area. The probability of sampling by size strata (p_mine_) was thus equal to the proportion of that mine size among all mines, divided by the proportion of zero attendees among all zero attending mines. Size was categorised as small, medium and large. The inverse probability weight, IPW_mine_, was equal to 1/ p_mine_. To reduce excessive variance introduced by this level of weighting, we applied a (heuristically chosen) shrinkage factor of 0.75 to the weights [21].

There may be further, unmeasured mine-level differential bias related to non-attendance, potentially unrelated to size. For example, mines with responsible management may encourage attendees to screen and may have better work practices that have led to a lower prevalence of disease. The converse situation may be a mine with poorer practices and worse disease outcomes in which miners were not given the opportunity to screen. The above scenario would lead to an underestimate of disease prevalence. Our ability to test whether this bias existed was limited. However, as we extended our cohort (a random, stratified sample of mines) to recruit from mines which had low or zero initial attendance, this allowed us to compare characteristics and outcomes in these “cohort extension” mines with those of other cohort participants. Limited by a small sample size in which to compare, this showed no difference in prevalence of key determinants of selection and outcome; thus no additional weighting was attempted on this basis.

**Summary miner weights**

To create summary individual inverse probability weights, IPW_summ_, we multiplied the two weights, IPW_ind_ and IPW_mine_.

**Effect of cohort sampling**

When inviting miners from cohort mines, although all miners were invited, miners with shorter work exposures were recommended to attend for screening. There was therefore potential that sampling for the nested cohort study may have introduced selection bias. Age, years of work and the final inverse probability weighting were visually inspected according to whether the participant was from a cohort mine, stratified by mine size. A sensitivity analysis IPW was calculated, which adjusted for a miner coming from a cohort mine (again, allowing for interaction with mine size). This was tested to observe any difference in subsequent silicosis prevalence estimates.

**Generalisability of ex-miners and community members**

To our knowledge, no truly representative sample of ex-miners is available. However, using data from a separate study co-authored by members of our group, we compared the characteristics of our sample with those of TB-negative ex-miners who attended the Occupational Health Service Centre (OHSC) at Kibong’oto Infectious Diseases Hospital (KIDH) between February 2018 and December 2020, when all screening was freely offered [22]. No subsequent weighting analysis was performed. No formal attempt was made to assess the generalisability of community participants.

**Results**

**Generalisability of current miners**

As noted in the main paper, attendance varied widely between mines. Five mines which included 300/1121 (26.8%) of miners achieved the high attendance outcome (>75%) (Figure S2.2 and Table S2.1). Among the 300 miners, 240 participants (80%) were from a single large mine (>50 miners), while 60 (20%) were from 4 mines smaller than 50 miners. The one large mine and one of the small mines were not part of the cohort study group; three of the small mines were from the cohort study. One small mine achieved attendance of >100% (11 persons from a mine of 5 or fewer miners). In general, cohort mines had a higher attendance and fewer zero attendance compared to non-cohort mines. The median attendance of cohort mines was 20% (IQR 6, 47%) and 5/23 (22%) had zero attendees. Among the non-cohort, the median attendance was 3% (IQR 0, 11%) and 65/172 (38%) had zero attendees.

As shown in Table S2.1, which presents key miner characteristics used in the weighting model across quartiles of attendance of the mine from which the miner came, larger mines tended to be in categories of higher attendance (e.g. making up 80% of the >=75% attendance category vs 48% of the <25% category). This supports the decision to allow interaction by mine size for all variables when determining inverse probability weights. In keeping with our observations during the screening programme, Supplement 8 of the main paper demonstrates that miners from smaller mines tended to be older, have a greater number of years of mine experience and, therefore, have a greater cumulative risk of comorbidities such as TB.

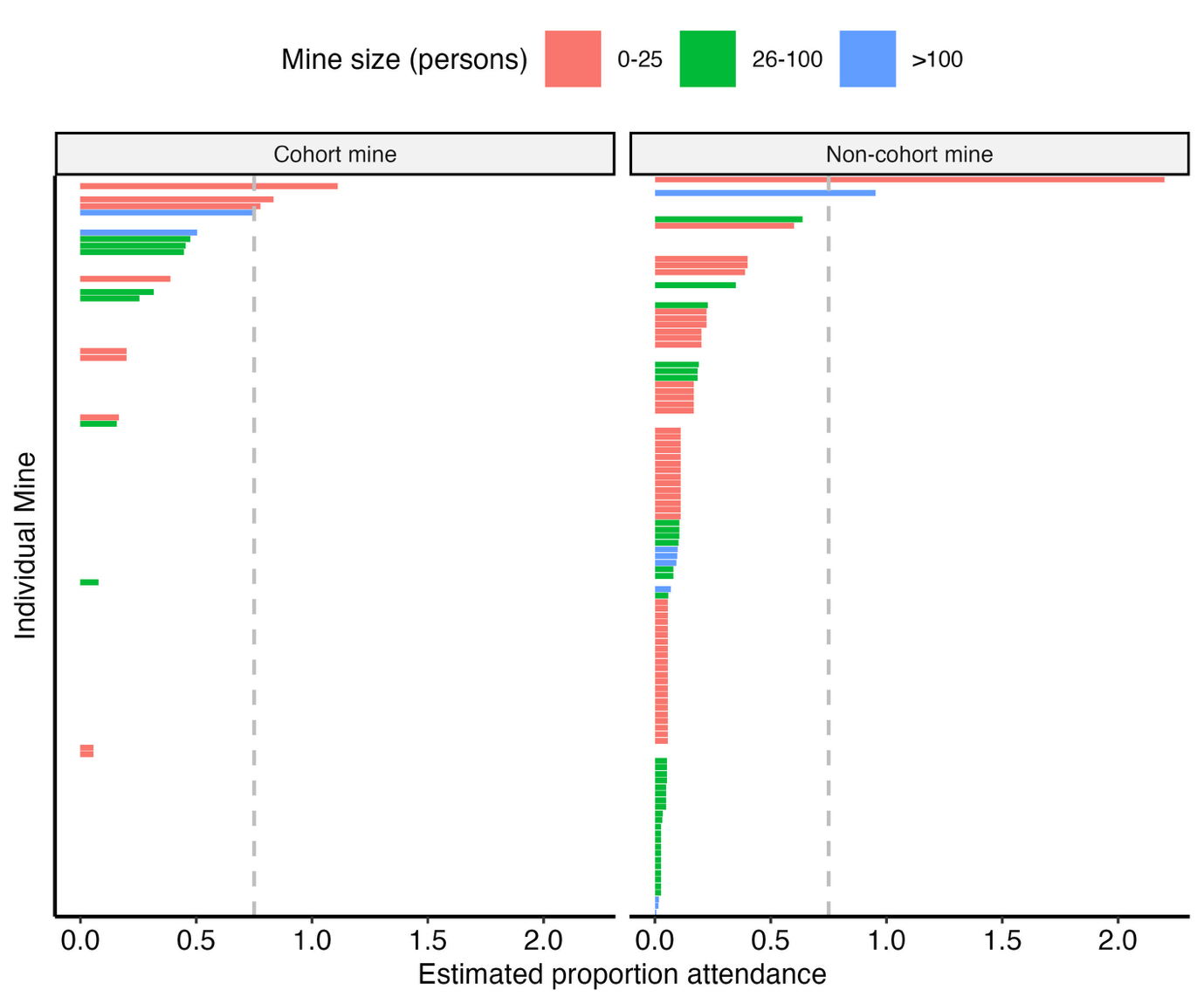

Figure S2.2. Estimated proportion of attendance at screening by individual mines, which have any attendees, stratified by mine size and study inclusion. Mines with no attendees (zero attendee mines) are not presented. Each horizontal bar represents a single mine, coloured by workforce size (0–25, 26–100, >100 persons). The dashed vertical line represents the 0.75 cut off used for high attendance.

Table S2.1. Key characteristics of miners, by quartile of the proportion who attended from their reported mine. Unknown category refers to miners who reported working in a mine which was not part of the sampling frame. For these participants, mine size was randomly distributed within the original mine size categories, such that 40% of missing values were in the 0-10 mine size group, 40% in the 11-25 mine size group and 20% in the 26-50 mine size group.

|  | < 0.25 (N=291) | 0.25-0.5 (N=144) | 0.5-0.75 (N=308) | >= 0.75 (N=300) | Unknown (N=78) | Total (N=1121) |
| --- | --- | --- | --- | --- | --- | --- |
| **Age (years)** |  |  |  |  |  |  |
| Median (Q1, Q3) | 40.0  (32.0, 46.5) | 42.0  (30.8, 48.2) | 33.0  (26.0, 44.0) | 38.0  (30.0, 45.0) | 44.0  (35.5, 52.0) | 38.0  (30.0, 46.0) |
| Missing | 0 | 0 | 0 | 0 | 0 | 0 |
| **Sex** |  |  |  |  |  |  |
| Male | 289 (99%) | 142 (99%) | 308 (100%) | 299 (100%) | 78 (100%) | 1116 (100%) |
| Female | 2 (1%) | 2 (1%) | 0 (0%) | 1 (0%) | 0 (0%) | 5 (0%) |
| Missing | 0 | 0 | 0 | 0 | 0 | 0 |
| **Years of work** |  |  |  |  |  |  |
| Median (Q1, Q3) | 10.0  (4.0, 19.0) | 8.0  (3.0, 19.5) | 6.0  (3.0, 10.0) | 7.0  (3.0, 15.0) | 15.5  (5.5, 23.0) | 8.0  (3.0, 15.0) |
| Missing | 6 | 1 | 0 | 2 | 4 | 13 |
| **Mine size** |  |  |  |  |  |  |
| Large (>50) | 141 (48%) | 78 (54%) | 305 (99%) | 240 (80%) | - | 764 (73%) |
| Small (≤50) | 150 (52%) | 66 (46%) | 3 (1%) | 60 (20%) | - | 279 (27%) |
| Missing | 0 | 0 | 0 | 0 | 78 | 78 |
| **HIV status** |  |  |  |  |  |  |
| Negative | 257 (96%) | 128 (94%) | 282 (99%) | 277 (96%) | 72 (100%) | 1016 (97%) |
| Positive | 12 (4%) | 8 (6%) | 3 (1%) | 12 (4%) | 0 (0%) | 35 (3%) |
| Missing | 22 | 8 | 23 | 11 | 6 | 70 |
| **Previous TB** |  |  |  |  |  |  |
| Yes | 41 (14%) | 26 (18%) | 10 (3%) | 35 (12%) | 12 (16%) | 124 (11%) |
| No | 244 (86%) | 115 (82%) | 293 (97%) | 257 (88%) | 62 (84%) | 971 (89%) |
| Missing | 6 | 3 | 5 | 8 | 4 | 26 |

**Inverse probability weights**

The stabilised individual inverse probability weights (IPWi_nd_), calculated from the logistic regression model had a positive skew with extremely high outliers, such that the median value was 0.93 (IQR 0.81, 1.11) and the range 0.43 to 11.6. Once truncated, the range was limited to 0.51 to 1.72. Those from the high attendance group had lower weighting values than those from the low attendance group, although these overlapped significantly. This overlap is also evident as the area under the curve (AUC) of the receiver operator characteristic (ROC) of the underlying model was 0.69. However, the calibration plot and Brier’s score (0.18) suggested at least moderate model discrimination [20].

Large (>100 miners) and medium (26 to 100 miners) sized mines were much more likely to have non-zero attendance (10/11 mines, 91% and 41/51, 80%, respectively) compared to small (<25 miners) mines (61/123, 50%). As a result, and following shrinkage, the mine-level probability weighting applied to small, medium and large mines was 1.21, 0.62 and 0.42, respectively (Table S2.2).

| Mine size group | Total mines in group | Mines with zero attendees | Probability of attendance (P_mine_) | Inverse probability weight following shrinkage (IPW_mine_) |
| --- | --- | --- | --- | --- |
| 0-25 | 123 | 62 | 0.78 | 1.21 |
| 26-100 | 51 | 10 | 2.01 | 0.62 |
| >100 | 11 | 1 | 4.34 | 0.42 |

Table S2.2. Inverse probability weights by mine size stratum. Probability of attendance /sampling is equal to proportion of that mine size among all mines, divided by the proportion of zero attendees among all zero attending mines. Inverse probability weight following shrinkage is equal to 1/P_mine_, with 0.75 shrinkage factors applied. IPW = inverse probability weight.

The final inverse probability weights (IPW_summ_) among active miners were distributed according to three, overlapping, positively skewed groups of miners from the three mine size categories (Figure S2.3). Broadly, this resulted in lower weighting for miners from large and medium sized mines and higher weighting for miners from smaller mines. Although miners from smaller mines had a higher weighting, as most miners in the sample came from the medium and larger mines, the median weighting value was 0.52, with an interquartile range of 0.39 to 0.77 and an overall range of 0.22 to 2.01.

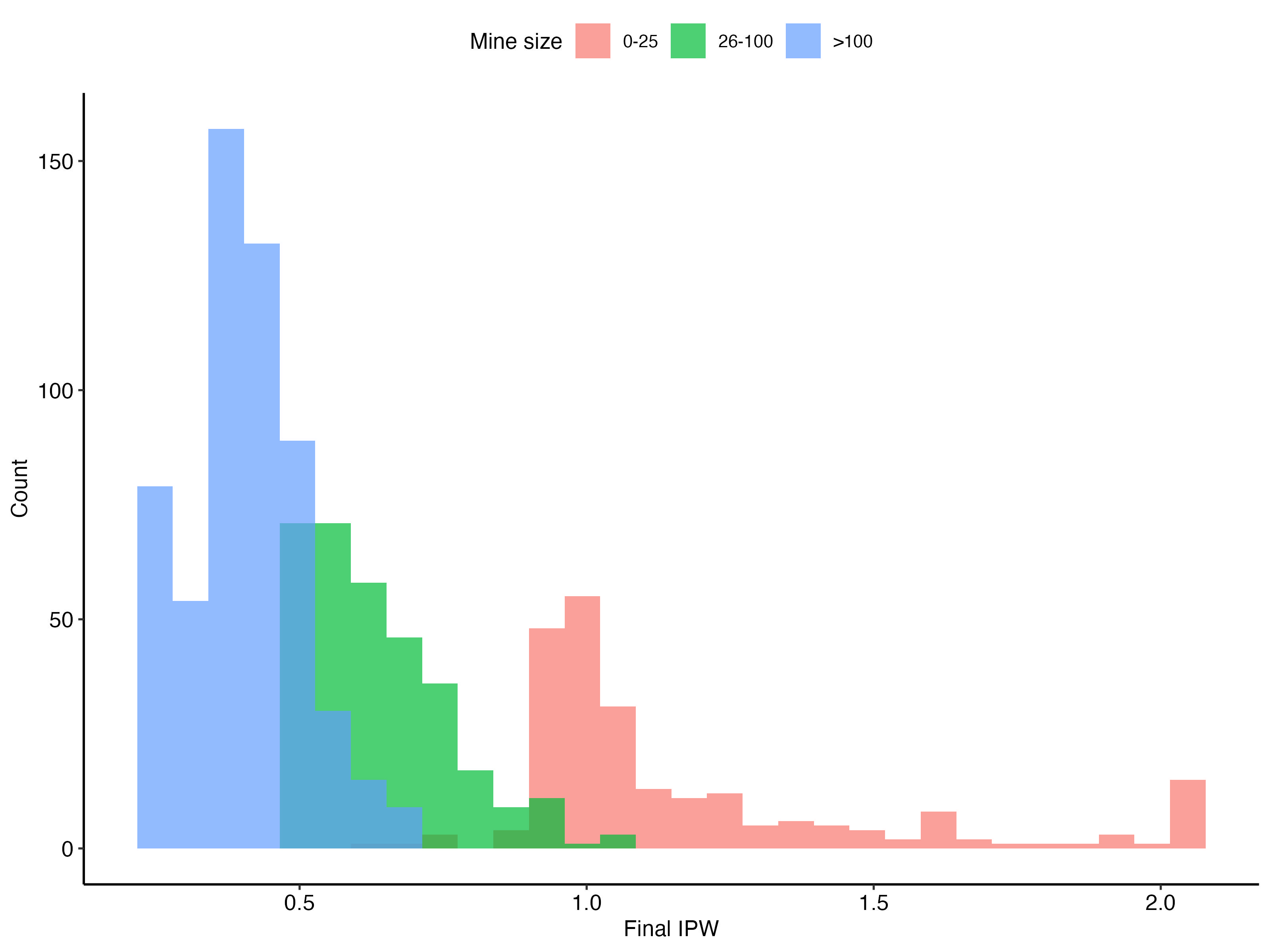

Figure S2.3. Histogram of final inverse probability weights (IPWs), by mine size

**Effect of cohort sampling on IPWs**

When stratified by mine size, the distribution of IPWs among miners who were from cohort and non-cohort mines was broadly similar (Figure S2.4). This was most evident among miners from larger mines among whom median weights were 0.80 (IQR 0.75, 0.91) and 0.81 (IQR 0.69, 0.98) for cohort and non-cohort mines. Among smaller mines median weights were slightly higher among non-cohort mines; 1.13 (IQR 0.92, 1.6) and 1.33 (IQR 1.02, 1.4) for cohort and non-cohort mines. This was likely due to selection of younger participants from the smaller cohort mines.

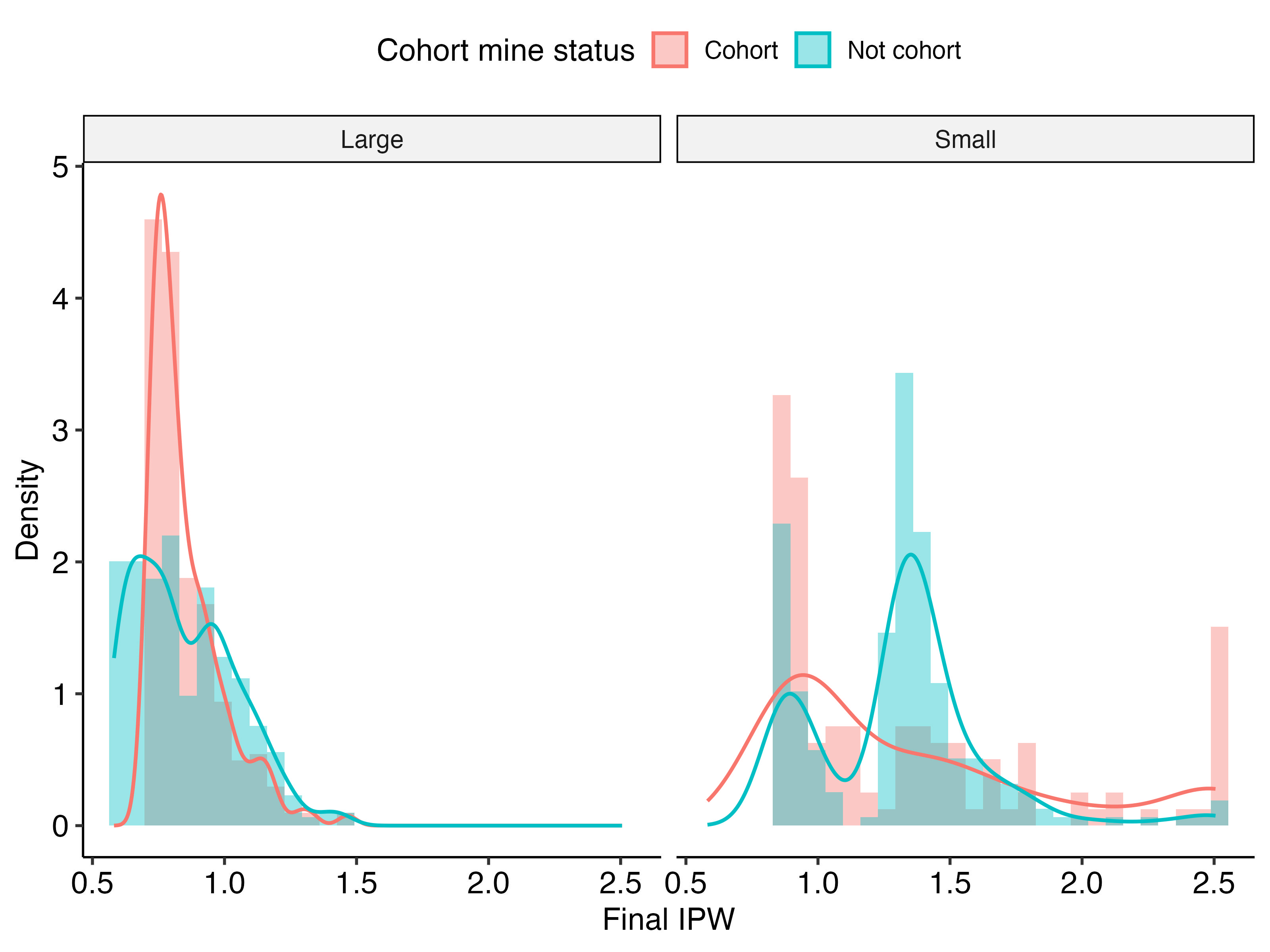

Figure S2.4. Density histogram with overlaid smoothed density curves of final inverse probability weights (IPWs) according to cohort status of the mine, stratified by mine size. Large mines were defined as having more than 50 miners, small mines 50 or fewer miners.

When the IPWs additionally adjusted for coming from a cohort mine were applied, weighted prevalence estimates among current miners were almost identical: silicosis prevalence 13.4% vs 13.4%, microbiological TB prevalence 4.4% vs 4.4% and combined clinical and microbiological TB prevalence 4.6% vs 4.7%.

**Generalisability of ex-miners**

When compared with 115 TB-negative ex-miners who attended the KIDH clinic between February 2018 and December 2020, the 93 ex-miners in our study population were slightly older; median age 49 (IQR 42, 57) years compared to median age 46 (IQR 40, 50) years, although the distribution of number of years of work was almost identical, both with a median of 10 years. Previous TB and smoking prevalence were lower in the clinic population than the study population, while HIV prevalence was slightly higher in the clinic population (6.2% vs 3.2%).

**Discussion**

Accurate inference from many previous studies of silicosis and tuberculosis prevalence among small-scale miners that have used self-presenting screening data has been limited by concerns regarding internal generalisability. Using inverse probability weights, this analysis has demonstrated that selection bias exists among our sample of small-scale miners in Northern Tanzania. The majority of the differences between participants appears to relate to reduced attendance of miners from smaller mines (0 to 25 miners). This resulted in systematically higher inverse probability weights for miners from small mines.

It is plausible, given that smaller mines tend to have older miners with longer exposure histories, that our sampling may have resulted in underestimates of disease prevalence. This would be in keeping with previous studies, among which studies which either comprehensively or systematically sample miners tended to have disease estimates in the higher ranges. For example, a study which used a complete sample of small-scale miners in China found a silicosis prevalence of 29.1% [23], while a study that used a randomised sampling strategy in Tanzania found a silicosis prevalence of 30% and microbiological TB prevalence of 6.1% [24].

In the main paper, these individualised weights were applied to adjust silicosis prevalence estimates among current miners for selection bias, and weighted and unweighted estimates were compared. In modelling analyses, the relationship between silica exposure and silicosis risk was assumed to be independent of selection bias; inverse probability weights were therefore not applied.

There are significant limitations to the methodology used in this analysis. When calculating individual level weights, coming from a high attendance mine, defined as >= 75%, is assumed to mean that the miner is representative of the underlying population. However, these mines may have features which caused them to be of high attendance and mean that the miners in them are not representative of the general mining population. For example, they may have more responsible management who provide a better level of nutrition to their miners or the mine may selectively recruit certain ethnic groups (e.g. Maasai). In addition, the cut off >= 75% still leaves potential for residual and considerable selection bias within the mine. In both cases the direction of bias caused was unclear but was plausibly largely non-differential. Additionally, misclassification of mine size was possible. As described in the main paper (Supplement 1), mine managers were asked to estimate the categorical size of their mine. As demonstrated by the single, small mine which had >100% recruitment (11 miners from a mine which reported 5 or fewer miners) some of these sizes may have been reported incorrectly. It is likely that this bias was non-differential; some mines which achieved >=75% may not have been included in the high attendance group, while it is possible one or more of the high attendance group may not have reached the >=75% threshold.

The inclusion of a nested cohort study may have influenced our analyses. Cohort participants were intended to be representative of the underlying population by using a random, stratified (based on mine size) approach to invite them. Two possible sources of selection bias resulted from this. First, as recruitment from our target population was incomplete, similar to the wider study, miners or mines with particular characteristics may have preferentially attended. As factors are likely to be the same in cohort and non-cohort mines, this bias was adjusted by the IPW process. Second, while all miners from cohort mines were invited, emphasis was placed on inviting miners who had 10 or less years of mine work experience. This may have resulted in an imbalanced attendance from these mines, with preference to younger miners with fewer years of work. This did appear to be the case among smaller mines, with a resulting difference in IPW distribution. However, when being from a cohort mine was adjusted for it did not influence estimates of silicosis or TB prevalence. This suggests that inclusion of a nested cohort did not influence our population estimates of silicosis or TB prevalence. Additional issues with our target population were that the >=75% attendance group only contained one mine larger than 25 miners, meaning representativeness of larger mines was reliant on this single mine and that medium sized mines were not represented. Despite these issues with our target population, the resultant ability of the model to correctly predict and discriminate outcomes was at least moderate.

The non-attendance of mines, according to size, appeared to have the greatest influence on the summary inverse probability weights. Although only three categories were used, that there appeared to be a trend towards smaller mines having more ‘zero attending mines’ suggests this was a true observation. Whilst this may represent true non-attendance, it could also be that these mines are either not active, or are intermittently active. However, our sampling frame was conducted face to face, suggesting these mines were indeed functioning on the day the sampling frame was performed. In addition, to allow for some such variability, we (conservatively) applied a 0.75 shrinkage factor to the IPW_mine_ estimates.

In conclusion, inter-mine variability exists and appears to influence attendance to TB and silicosis screening. Non-attendance according to size appears to be the most significant influence on attendance. This analysis demonstrates the importance of developing a clear understanding of the underlying population. Future studies of small-scale miners (or similar industries) should ensure a good quality sampling frame is available and, ideally, use representative sampling methods.
