## Supplement 3 for "The prevalence and determinants of silicosis among current and ex-gemstone miners in Mererani, northern Tanzania: a cross-sectional study"

**Supplementary Methods 3: Estimation of cumulative respirable crystalline silica (RCS) exposure**

**3.1 Formula**

Individualised cumulative RCS exposure (mg/m³-years) was estimated as the sum across each participant’s job roles of:

**Cumulative RCS = Σ (y × t × j)**

- **y** = number of whole-year equivalents spent at work in the role, calculated as the number of years mining multiplied by the reported proportion of the year spent at work (whole = 1, most = 0.75, half = 0.5, small part = 0.25). For the majority (943/1,121, 84%) this was the whole year.
- **t** = a factor expressing the participant’s work pattern relative to a standard working year of 270 days of 8 hours per day (2,160 hours) [1,2].
- **j** = the estimated time-weighted average (TWA) silica concentration (mg/m³) in the participant’s job role.

**3.2 Factor t**

For cohort miners, exact values were estimated from their reported work patterns (days per week, hours per day). For other current miners, we used the detailed work descriptions provided by cohort miners to calculate a mean of 62.3 hours per week. Based on conversations with miners and ex-miners, this was adjusted to allow four weeks off work per year (48.1 weeks worked per year). This resulted in a summary factor t of 1.31 for non-cohort current miners.

**3.3 Job-zone intensities (j)**

Three studies have measured TWA silica exposures among miners in Mererani. Bratveit et al [3] and Mbuya et al [4], although separated by over 20 years, provide remarkably similar findings. A third, more recent study, by Nota et al [5], demonstrates much higher exposures, particularly for rock drillers, who had median exposure intensities of 247 mg/m³. All samples were taken over 4 to 8 hour recordings.

For simplicity, and in lieu of apparent fluidity of roles, we ascribed silica intensity to two job zones:

**Supplementary Table 3.1. Dust zones and ascribed silica intensities**

| **Dust zone** | **Roles included** | **Ascribed TWA (mg/m³)** | **Basis** |
| --- | --- | --- | --- |
| High | Anyone who ever reported working as a driller or blaster | 2.4 | Median among drillers, Bratveit et al [3]; approximately the upper quartile (2.88 mg/m³) in Mbuya et al [4] |
| Low | Carriers, managers, security and all other roles | 1.0 | Median reported by Bratveit et al for shovelling and carrying roles [3]; similar to the median in Mbuya et al (1.2 mg/m³) [4] |

Notably, the ascribed intensities are many times higher than recommended limits and than the exposures reported in all major studies that estimate exposure-response relationships [1,6].

**3.4 Participants with more than one role**

If workers reported more than one role, the allocation of years differed by group. Among cohort miners, for whom years in the current role were available, other roles were divided equally among the remaining reported years of work, before the reported start of the current role. For other current miners, we assumed the current role had been performed for 75% of working life, with remaining roles divided equally among the remaining period. This assumption was based on a median duration of exposure among non-cohort current miners of 10 years, and on the mean of 3 years in the first role among cohort miners reporting more than two roles. Furthermore, 34/328 (10%) of miners who reported previous roles had more than one previous role.

**3.5 Worked example**

A 32-year-old cohort miner with 9 years of mining work, currently working as a below-ground carrier but previously working for 1 year as a driller. He works 3 days per week, 12 hours per day, all year round.

- Work-pattern factor, t = (12 hours × 3 days × 48.1 weeks × 1 [fraction of year worked]) / 2,160 hours (270 days × 8 hours) = 0.80
- Most recent job: carrier (j = 1 mg/m³) for 8 years (y) = 8 mg/m³-years
- Previous job: driller (j = 2.4 mg/m³) for 1 year (y) = 2.4 mg/m³-years
- Cumulative RCS = (0.80 × 8) + (0.80 × 2.4) = **8.34 mg/m³-years**

**3.6 Modelling of cumulative exposure**

Cumulative RCS was modelled as a restricted cubic spline in logistic regression, stratified by miner and ex-miner status. For miners, we used default knot quantiles of 0.05, 0.35, 0.65 and 0.95 [7], equivalent to cumulative exposures of 1.4, 9.8, 26.9 and 71.8 mg/m³-years. For ex-miners, in whom data were sparser, we used knots at the 0.1, 0.5 and 0.9 quantiles [7], equivalent to 3.5, 28.2 and 73.8 mg/m³-years. Dust zone was not included as an adjustment variable because it is intrinsic to cumulative exposure. The reference exposure was 4 mg/m³-years, to allow comparison with our group’s previous meta-analysis [1].

**3.7 Latency**

Disease latency was defined as the time from first exposure to the earliest possible diagnosis. For ex-miners, latency was estimated as years since leaving mining plus total years worked. For current miners, latency was current age minus reported age at first mining exposure. If the reported age at starting mining was 10 years or less (20 individuals), the value was considered a transcription error and set to missing, and age minus reported years of mining was used instead. Where estimated latency was shorter than reported mining duration (n=114/1,122, 10%; difference range 1–7 years), latency was assumed equal to years of work.

**3.8 Assumptions and limitations**

Intensity measurements were sparse and taken over a long period. The job exposure matrix is coarse (two zones), and the low-zone category likely includes a wide range of roles, so that using the median from published studies may over-estimate exposure for some workers (for example, those in largely surface roles such as camp chefs). The high zone includes ever drilling or blasting, although drilling may carry a higher exposure than blasting. Assuming that long shifts (18 to 24 hours) carry the same dust-zone exposure throughout, particularly if reported for more than 3–4 days per week, may not reflect longer breaks or sleeping areas with lower exposures, although miners with silicosis admitted to KIDH reported spending up to six days per week, including sleeping, deep inside the mines. Self-reported years of work showed clear digit preference. We nevertheless considered the benefit of an estimation method that includes role(s), work pattern and duration to be worth the potential imprecision, particularly as other options (such as adjustment in modelling) have similar limitations. Ideally, more exposure measurements would improve the intensity estimates for different roles. Our cumulative exposure estimates are several-fold higher than those from other large miner cohorts [6].
