## Supplementary figures and images for "The prevalence and determinants of silicosis among current and ex-gemstone miners in Mererani, northern Tanzania: a cross-sectional study"

### Supplement 4

#### Slide 1
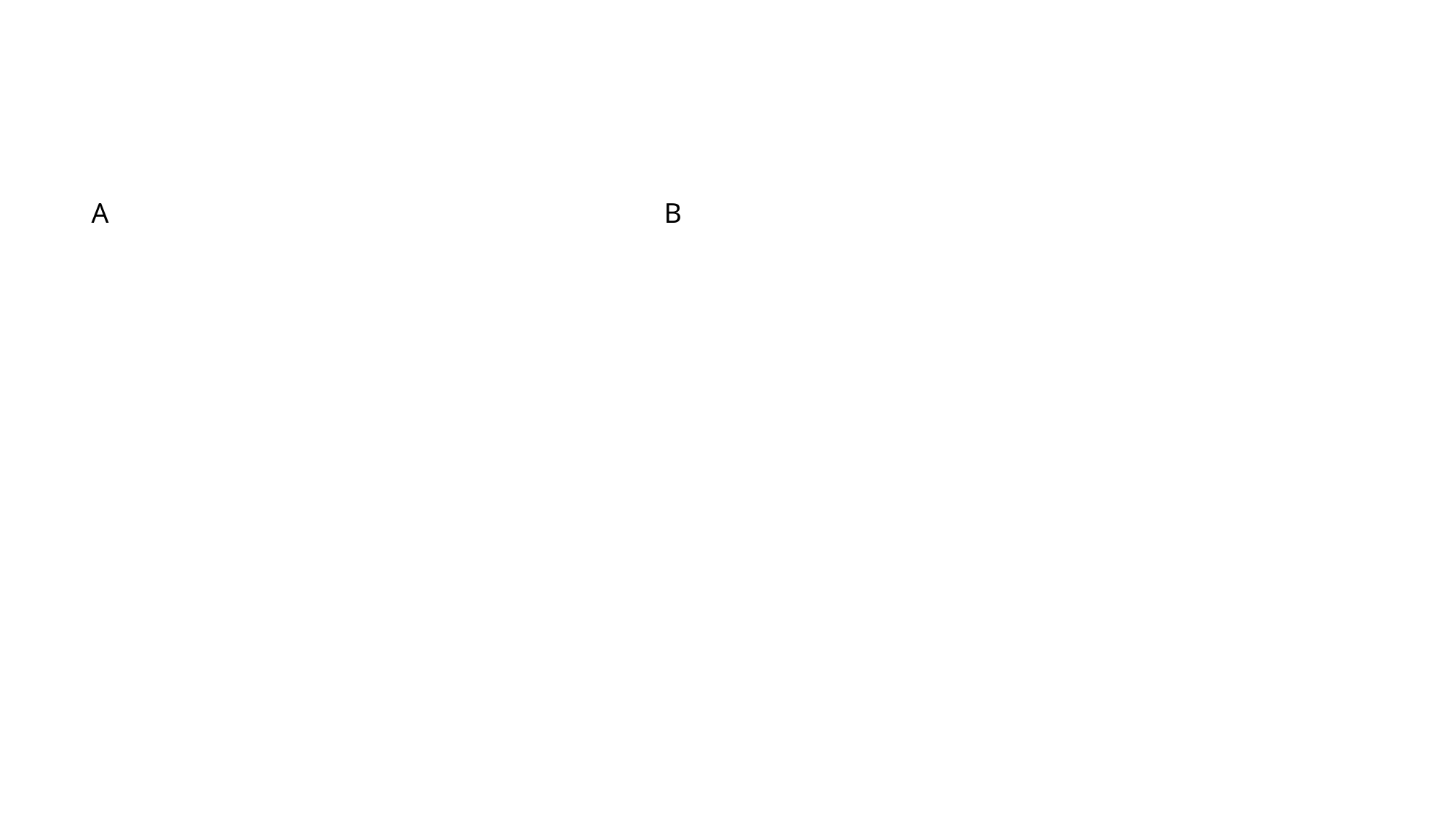

A
B

### Supplement 6

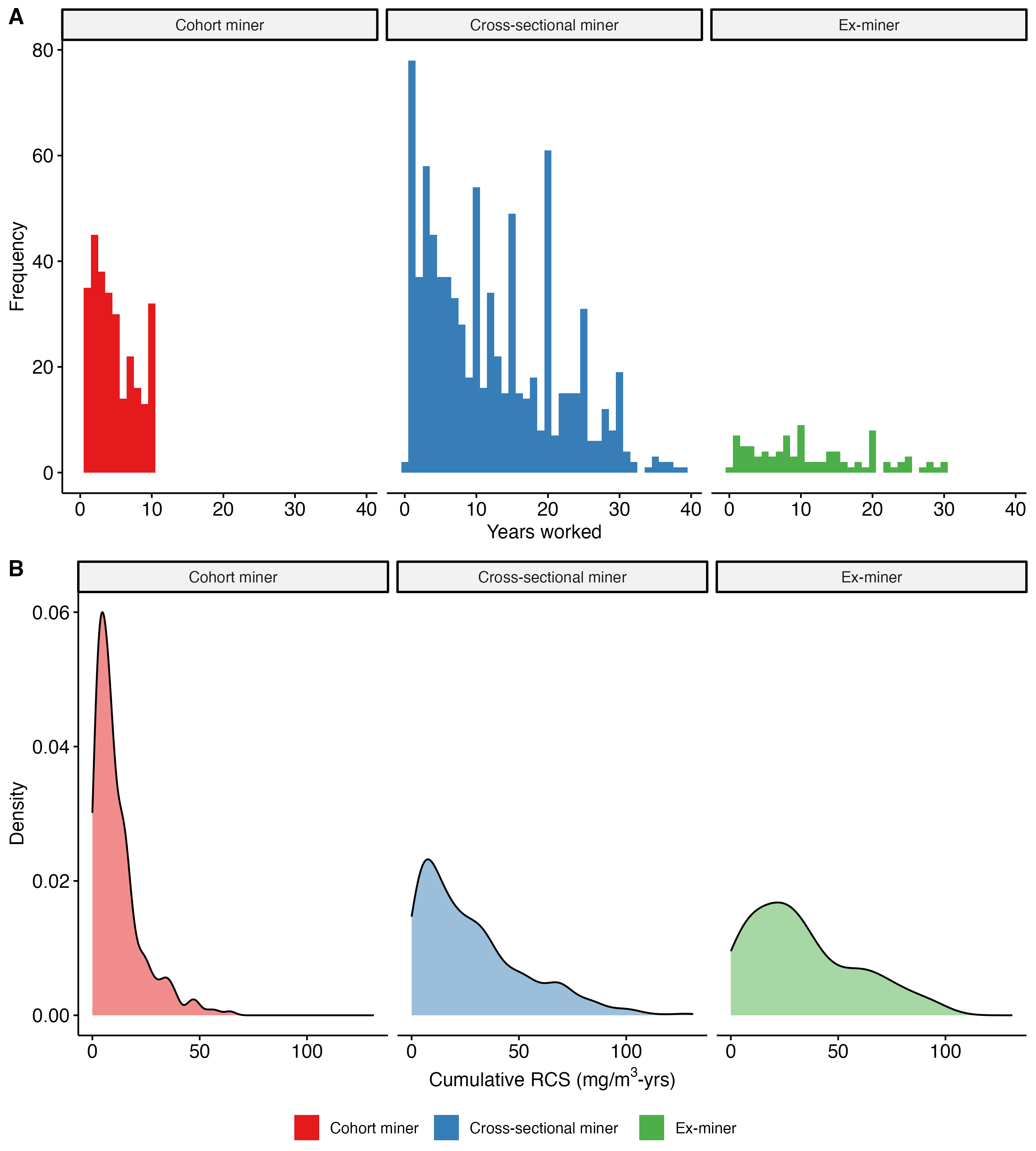
