## Supplement 5 for "The prevalence and determinants of silicosis among current and ex-gemstone miners in Mererani, northern Tanzania: a cross-sectional study"

### Slide 1
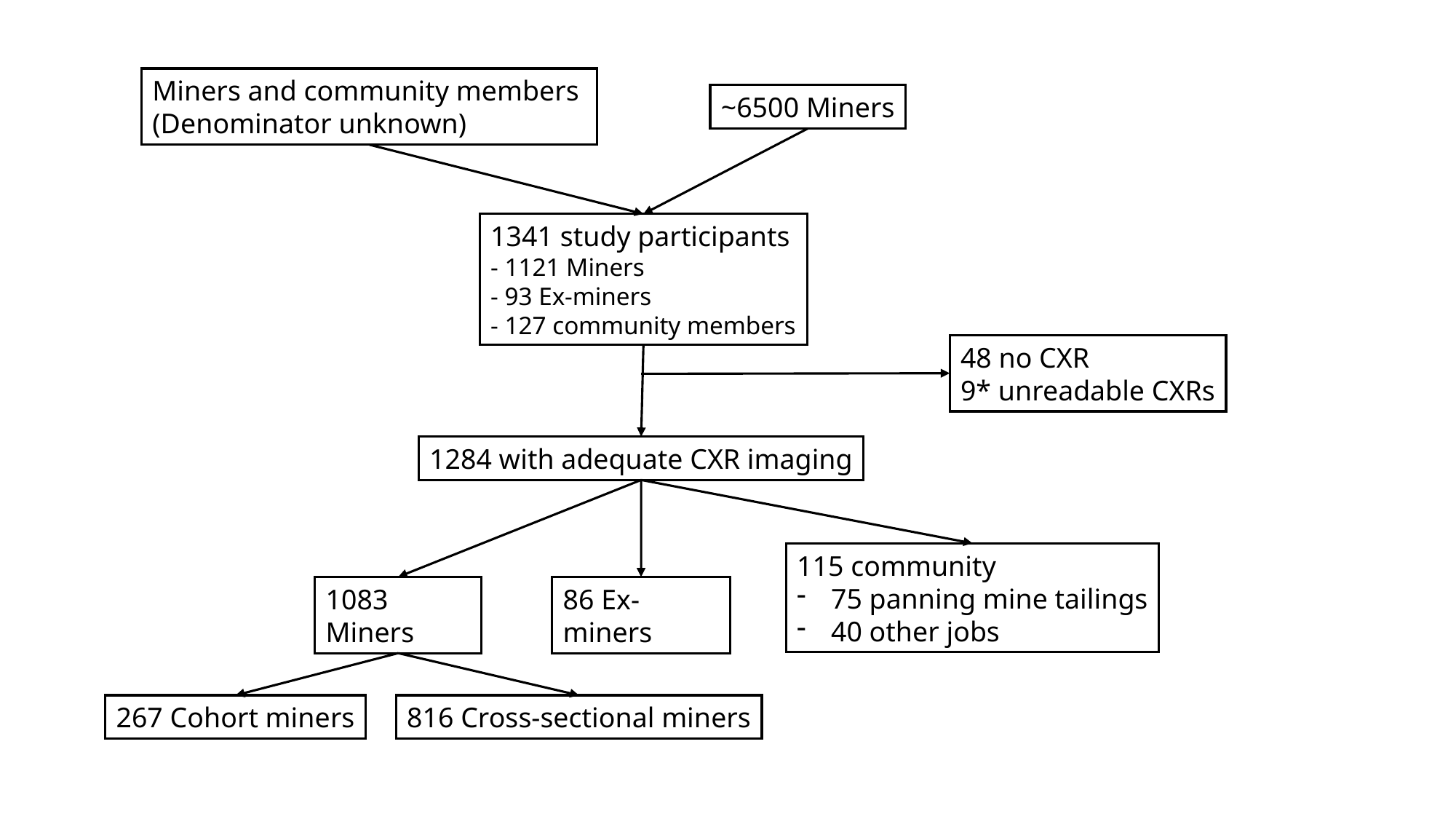

Miners and community members
(Denominator unknown)
~6500 Miners
1341 study participants
- 1121 Miners
- 93 Ex-miners
- 127 community members
48 no CXR
9* unreadable CXRs
1284 with adequate CXR imaging
115 community
75 panning mine tailings
40 other jobs
1083 Miners
86 Ex-miners
267 Cohort miners
816 Cross-sectional miners
