## Supplement 8 for "The prevalence and determinants of silicosis among current and ex-gemstone miners in Mererani, northern Tanzania: a cross-sectional study"

Supplement 6. Two-by-two table of silicosis (defined by >= ILO 1/0) by Reader A and Reader B

|  |  | Reader A | |  |
| --- | --- | --- | --- | --- |
|  |  | Silicosis (≥ ILO 1/0) | No silicosis | Total |
| Reader B | Silicosis (≥ ILO 1/0) | 149 | 133 | 282 |
|  | No silicosis | 18 | 984 | 1002 |
|  | Total | 167 | 1117 | 1284 |

Table note: Among readable CXRs, as defined by both readers (n=1284)
