## Supplement 7 for "The prevalence and determinants of silicosis among current and ex-gemstone miners in Mererani, northern Tanzania: a cross-sectional study"

### **Supplement 7:** Characteristics of community members, by silicosis status

|  | No silicosis (N=107) | Silicosis (N=10) | Total (N=117) |
| --- | --- | --- | --- |
| **Age category** |  |  |  |
| 0-30 | 6 (5.6%) | 1 (10.0%) | 7 (6.0%) |
| 31-40 | 11 (10.3%) | 2 (20.0%) | 13 (11.1%) |
| 41-60 | 58 (54.2%) | 3 (30.0%) | 61 (52.1%) |
| >60 | 32 (29.9%) | 4 (40.0%) | 36 (30.8%) |
| Missing | 0 | 0 | 0 |
| **Sex** |  |  |  |
| Male | 45 (42.1%) | 4 (40.0%) | 49 (41.9%) |
| Female | 62 (57.9%) | 6 (60.0%) | 68 (58.1%) |
| Missing | 0 | 0 | 0 |
| **Job category** |  |  |  |
| Panning mine tailings | 71 (66.4%) | 6 (66.7%) | 77 (66.4%) |
| Selling food/drink | 4 (3.7%) | 1 (11.1%) | 5 (4.3%) |
| Other | 32 (29.9%) | 2 (22.2%) | 34 (29.3%) |
| Missing | 0 | 1 | 1 |
| **Previous TB** |  |  |  |
| Yes | 5 (4.8%) | 3 (30.0%) | 8 (7.0%) |
| No | 99 (95.2%) | 7 (70.0%) | 106 (93.0%) |
| Missing | 3 | 0 | 3 |
| **HIV status (combined)** |  |  |  |
| Negative | 82 (87.2%) | 6 (85.7%) | 88 (87.1%) |
| Positive | 12 (12.8%) | 1 (14.3%) | 13 (12.9%) |
| Missing | 13 | 3 | 16 |
| **Ever smoker** |  |  |  |
| Yes | 18 (16.8%) | 3 (30.0%) | 21 (17.9%) |
| No | 89 (83.2%) | 7 (70.0%) | 96 (82.1%) |
| Missing | 0 | 0 | 0 |
| **Years panning mine tailings** |  |  |  |
| 0-10 years | 44 (63.8%) | 2 (33.3%) | 46 (61.3%) |
| 11-20 years | 14 (20.3%) | 2 (33.3%) | 16 (21.3%) |
| >20 years | 11 (15.9%) | 2 (33.3%) | 13 (17.3%) |
| Missing | 38 | 4 | 42 |
| **ILO major category** |  |  |  |
| Category 0 | 9 (8.4%) | 0 (0.0%) | 9 (7.7%) |
| Category 1 | 0 (0.0%) | 7 (70.0%) | 7 (6.0%) |
| Category 2 | 0 (0.0%) | 1 (10.0%) | 1 (0.9%) |
| Category 3 | 0 (0.0%) | 2 (20.0%) | 2 (1.7%) |
| NA | 98 (91.6%) | 0 (0.0%) | 98 (83.8%) |
