## Supplement 9 for "The prevalence and determinants of silicosis among current and ex-gemstone miners in Mererani, northern Tanzania: a cross-sectional study"

Supplementary Table 8. Table of coefficients of sensitivity analyses for current miners. The model labelled “+ smoking/cannabis” compared to the fully adjusted model presented in Supplementary Table 3.8; all other models are based on the primary outcome model, adjusted only for dust zone.

| Model | Term | Odds ratio (95% CI) |
| --- | --- | --- |
| All | 0-4 years | 1 (ref) |
| + smoking/cannabis | 5-9 years | 2.0 (0.9-4.6) |
| + smoking/cannabis | 10-14 years | 3.6 (1.6-8.2) |
| + smoking/cannabis | 15-19 years | 10.7 (4.9-23.3) |
| + smoking/cannabis | >=20 years | 13.5 (6.7-27.3) |
| Exposure latency | 5-9 years | 1.9 (0.7-5.2) |
| Exposure latency | 10-14 years | 5.6 (2.3-14) |
| Exposure latency | 5-19 years | 7.2 (2.9-17.9) |
| Exposure latency | >=20 years | 17.2 (7.8-38) |
| Outcome as ILO >= 1/1 | 5-9 years | 1.9 (0.8-4.8) |
| Outcome as ILO >= 1/1 | 10-14 years | 4.1 (1.7-9.5) |
| Outcome as ILO >= 1/1 | 15-19 years | 10.7 (4.8-24.2) |
| Outcome as ILO >= 1/1 | >=20 years | 15.7 (7.6-32.5) |
| Exclude active TB | 5-9 years | 2 (0.8-4.9) |
| Exclude active TB | 10-14 years | 3.7 (1.5-8.8) |
| Exclude active TB | 15-19 years | 11.7 (5.2-26.5) |
| Exclude active TB | >=20 years | 15.5 (7.4-32.2) |
| Reader B silicosis | 5-9 years | 1.5 (0.9-2.6) |
| Reader B silicosis | 10-14 years | 2.6 (1.5-4.5) |
| Reader B silicosis | 5-19 years | 7.2 (4.2-12.4) |
| Reader B silicosis | >=20 years | 9.1 (5.8-14.4) |
| Latency >= 10 years | 5-9 years | 0.5 (0.1-2.6) |
| Latency >= 10 years | 10-14 years | 0.4 (0.1-1.6) |
| Latency >= 10 years | 15-19 years | 1.7 (0.5-6.3) |
| Latency >= 10 years | >=20 years | 2.3 (0.6-8.1) |
| Acceptable quality | 5-9 year | 2.7 (1.1-6.6) |
| Acceptable quality | 10-14 years | 3.2 (1.2-8.4) |
| Acceptable quality | 15-19 years | 10.4 (4.3-25.1) |
| Acceptable quality | >=20 years | 16.3 (7.5-35.4) |
