## Supplement 10 for "The prevalence and determinants of silicosis among current and ex-gemstone miners in Mererani, northern Tanzania: a cross-sectional study"

Odds ratios, compared to reference of 4 mg/m3-years, and predicted probabilities of silicosis over a range of cumulative silica exposure levels

| Cumulative RCS (mg/m^3^-years) | Odds ratio (95% CI) | Predicted probability (95% CI) |
| --- | --- | --- |
| Miners | | |
| 2 | 0.83 (0.36, 1.9) | 0.02 (0, 0.04) |
| 4 | 1 (ref) | 0.03 (0.01, 0.04) |
| 10 | 1.74 (1.17, 2.6) | 0.04 (0.03, 0.06) |
| 20 | 3.91 (2.67, 5.72) | 0.09 (0.06, 0.13) |
| 40 | 10.7 (7.97, 14.3) | 0.22 (0.17, 0.27) |
| 60 | 15.31 (11.5, 20.4) | 0.29 (0.23, 0.35) |
| 100 | 18.84 (9.72, 36.5) | 0.33 (0.19, 0.48) |
| Ex-miners | | |
| 2 | 0.96 (0.29, 3.15) | 0.17 (0, 0.33) |
| 4 | 1 (ref) | 0.17 (0.02, 0.33) |
| 10 | 1.14 (0.51, 2.56) | 0.19 (0.07, 0.32) |
| 20 | 1.45 (0.8, 2.63) | 0.23 (0.13, 0.34) |
| 40 | 2.77 (1.35, 5.71) | 0.37 (0.2, 0.54) |
| 60 | 6.57 (3.22, 13.4) | 0.58 (0.41, 0.75) |
| 100 | 44.4 (5.50, 358.9) | 0.90 (0.72, 1.00) |

Predicted probability of silicosis according to cumulative silica exposure, in the mode category of ‘High’ dust zone

A. Miners

B. Ex-miners

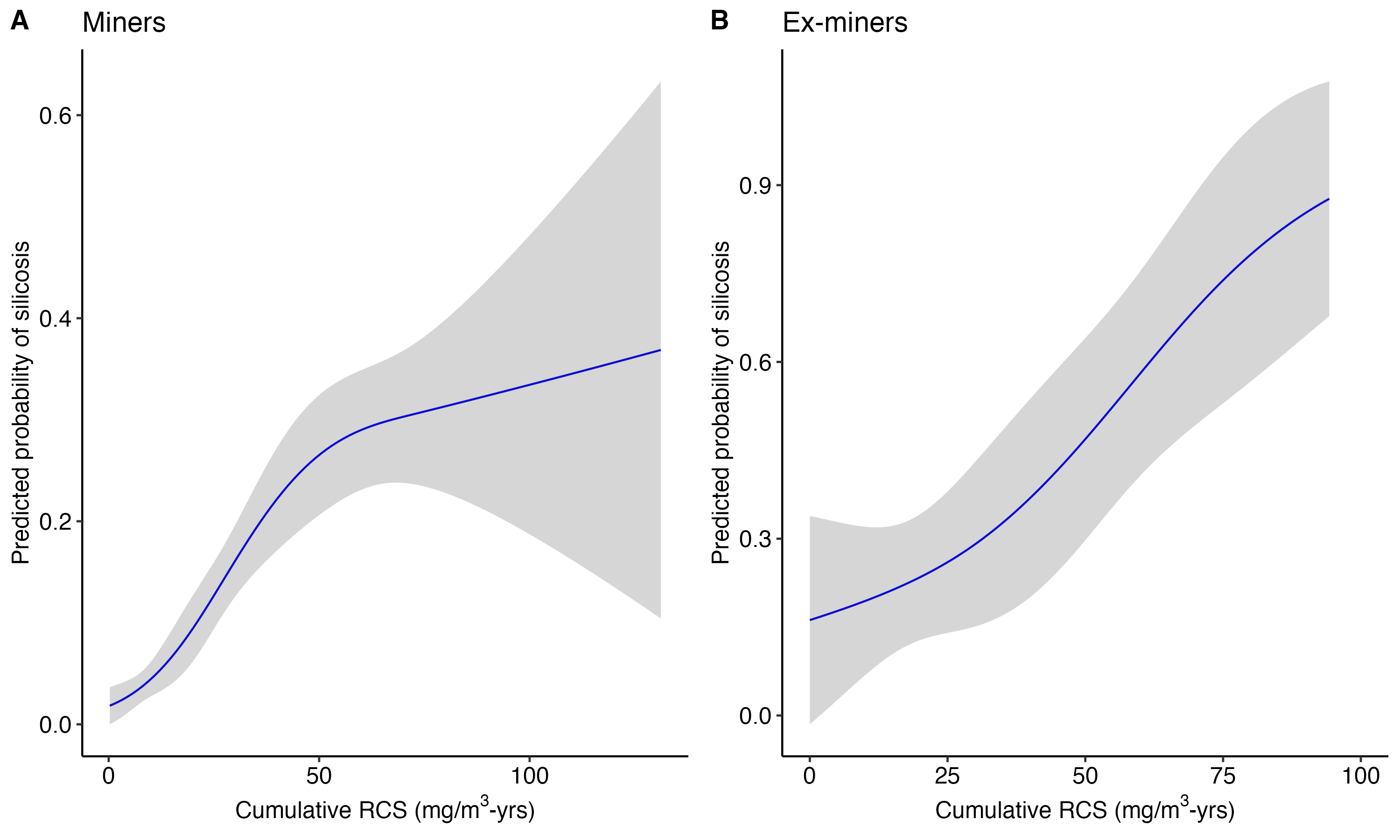
