## Supplement 11 for "The prevalence and determinants of silicosis among current and ex-gemstone miners in Mererani, northern Tanzania: a cross-sectional study"

Supplementary Table . Odds ratios of silicosis following adjustment for water use and mine size

| Risk factor | Odds ratio |
| --- | --- |
| **Water use** |  |
| Never | 1 (Ref) |
| Rarely | 0.5 (0.3-1) |
| Often | 0.5 (0.3-1) |
| Always | 0.6 (0.3-1.3) |
| **Age category** |  |
| 0-4 years | 1 (Ref) |
| 5-9 years | 2 (0.9-4.7) |
| 10-14 years | 3.7 (1.6-8.4) |
| 15-19 years | 10.5 (4.8-22.8) |
| >=20 years | 13.7 (6.8-27.7) |
| **Dust zone** |  |
| Low dust zone | 1 (Ref) |
| High dust zone | 1 (0.7-1.5) |
| **Size of mine** |  |
| Small (0-25 miners) | 1 (Ref) |
| Medium (26-100 miners) | 0.7 (0.4-1.2) |
| Large (>100 miners) | 0.7 (0.4-1.1) |
