## Supplement 12 for "The prevalence and determinants of silicosis among current and ex-gemstone miners in Mererani, northern Tanzania: a cross-sectional study"

Supplement 12. Proportion of silicosis among categories of previous TB treatment

A.

|  | No silicosis (N=1012) | Silicosis (N=157) | Total (N=1169) |
| --- | --- | --- | --- |
| No previous TB | 915 (92.2%) | 77 (7.8%) | 992 (100.0%) |
| Previous TB – pre mining exposure | 12 (60.0%) | 8 (40.0%) | 20 (100.0%) |
| Previous TB – post mining exposure | 62 (47.0%) | 70 (53.0%) | 132 (100.0%) |
| Missing | 23 | 2 | 25 |

B. Predicted probabilities of silicosis by years of work and timing of previous TB (high dust zone, “Rarely” water use). (n=1169)

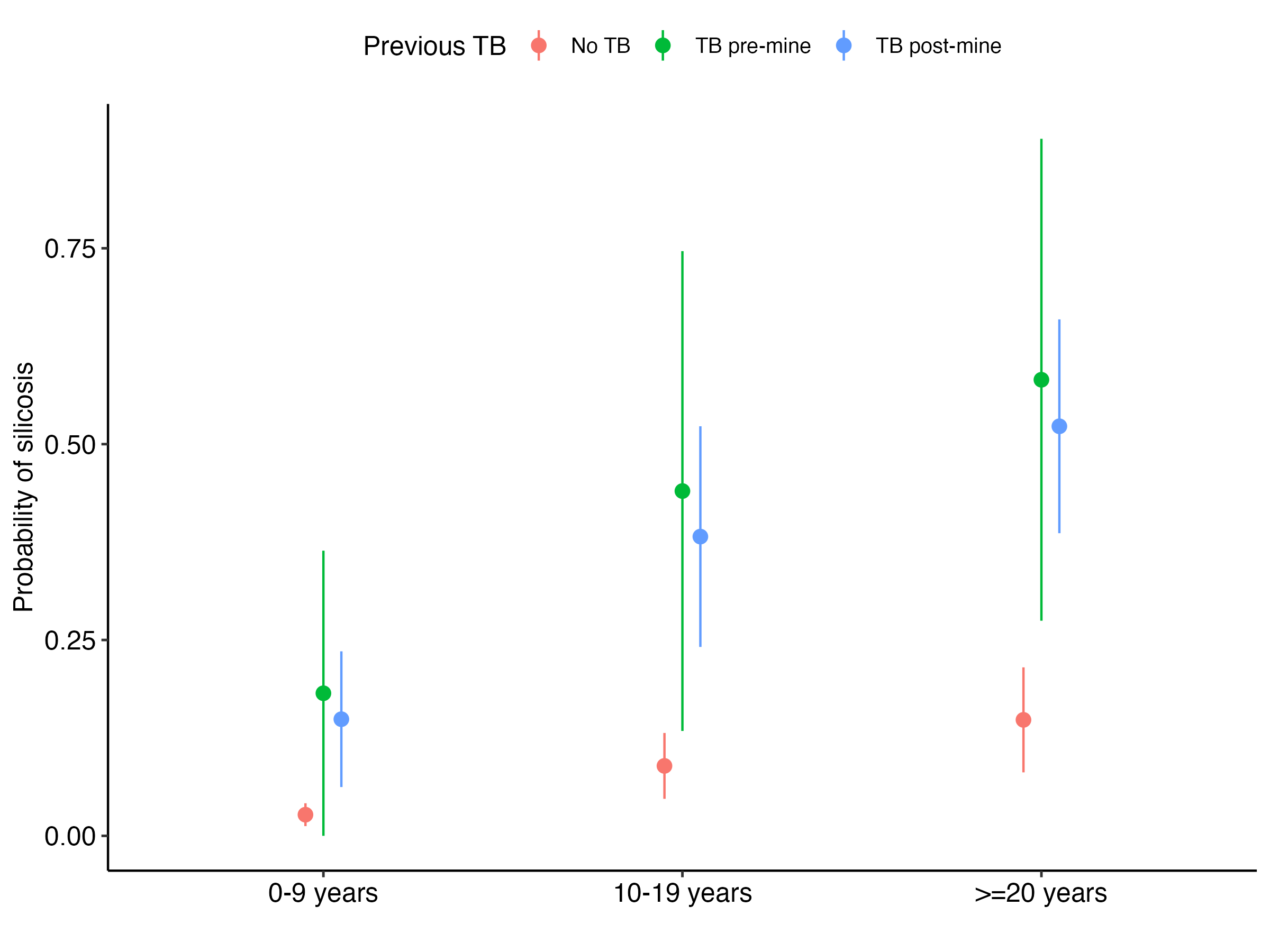
